# Statistical Analysis Plan for Adolescent Resilience-Building in Urban Slums - A Multifaceted Implementation Trial of Life Skills Education in India (ANUMATI 2.0)

**DOI:** 10.64898/2026.12.15.26370291

**Authors:** Aman Rastogi, Arpita Ghosh, Laurent Billot, David Peiris, Pallab Maulik, the Management Committee

## Abstract

**Background:** ANUMATI 2.0 tests whether a Life Skills Education Programme (LSEP) can improve wellbeing, depression symptoms, and lead to a reduction in other non-communicable disease risk factors in adolescents relative to enhanced usual care. It is delivered either in person or through social media to adolescents aged 15–19 who have, or are at high risk of, depression or suicide and live in urban slums in India. This is the trial’s statistical analysis plan (SAP), finalised before unblinding.

**Methods:** ANUMATI 2.0 is a parallel-group, three-arm, superiority cluster randomised trial with baseline measures. It covers 105 slum clusters in New Delhi and Hyderabad/Secunderabad. Using covariate-constrained randomisation, clusters were allocated 1:1:1 to in-person LSEP, social media-delivered LSEP or enhanced usual care. Participants are adolescents aged 15–19 years with a PHQ-9 score ≥10 and/or a score ≥2 on the PHQ-9 suicide item. The target sample is 25 per cluster, 2,625 in total. Outcomes are assessed at baseline, 6 months and 12 months. The primary outcome is PHQ-9 score at 12 months. It is analysed using a repeated-measures linear mixed model at the individual level, accounting for clustering, and the two intervention-vs-control comparisons are tested with Holm–Bonferroni correction. Secondary outcomes are remission, quality of life, suicidal ideation, resilience, and tobacco and alcohol use.

## 1 Administrative Information

### 1.1 Study identifiers

- Protocol version: V6, 9 Jul 2025.
- Clinical Trials Registry-India, Identifier: CTRI/2024/08/072338. Registered on August 12, 2024.

### 1.2 Revision History

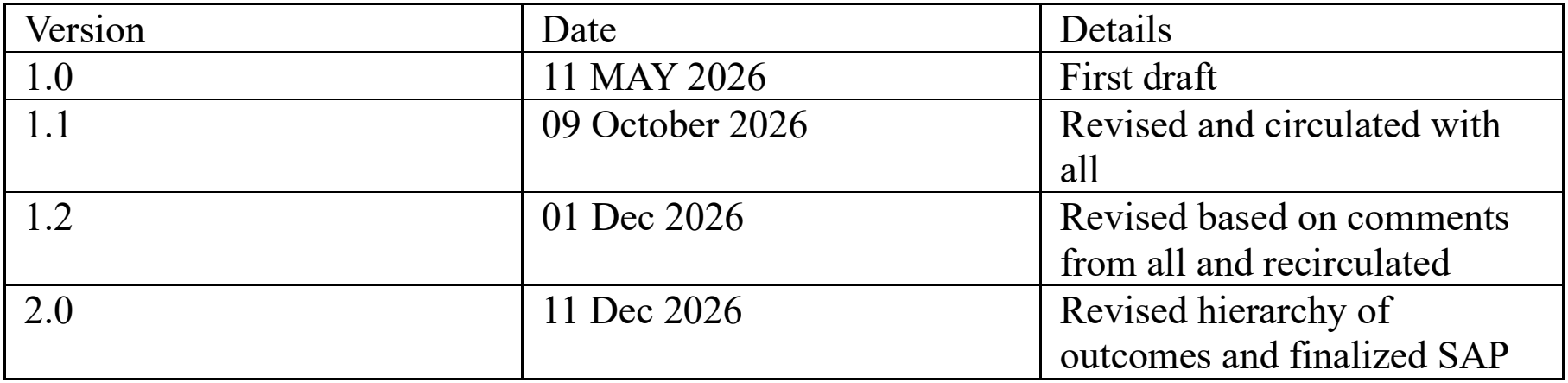

| Version | Date | Details |
|---|---|---|
| 1.0 | 11 MAY 2026 | First draft |
| 1.1 | 09 October 2026 | Revised and circulated with all |
| 1.2 | 01 Dec 2026 | Revised based on comments from all and recirculated |
| 2.0 | 11 Dec 2026 | Revised hierarchy of outcomes and finalized SAP |

### 1.3 Contributors to Statistical Analysis Plan

| Title and name | Affiliation | Role on study | Contribution to the SAP |
|---|---|---|---|
| Aman Rastogi | The George Institute for Global Health | Study statistician | Developed the SAP |
| Dr Arpita Ghosh | The George Institute for Global Health | Study statistician | Reviewed and edited every version |
| Prof Laurent Billot | The George Institute for Global Health | Study statistician | Reviewed and edited every version |
| Prof David Peiris | The George Institute for Global Health | PI | Reviewed and edited every version |
| Prof Pallab Maulik | The George Institute for Global Health | PI | Reviewed and provided critical input to all versions |

## 2 Approval

The undersigned have reviewed this plan and approve it as final. They find it to be consistent with the requirements of the protocol as it applies to their respective areas. They also find it to be compliant with ICH-E9 principles and, in particular, confirm that this analysis plan was developed in a completely blinded manner, i.e. without knowledge of the effect of the intervention(s) being assessed.

Aman Rastogi

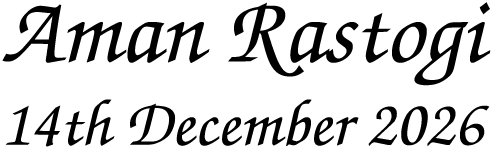

Dr Arpita Ghosh

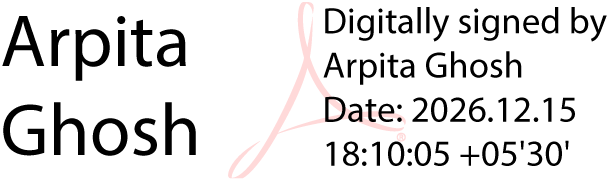

Professor Laurent Billot

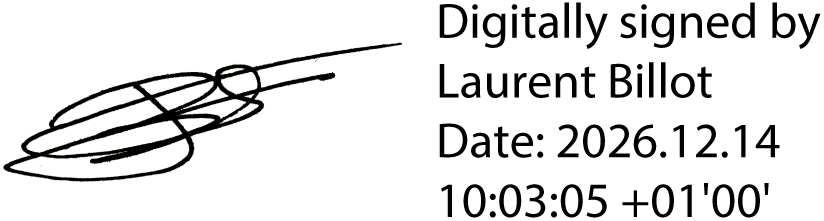

Professor David Peiris

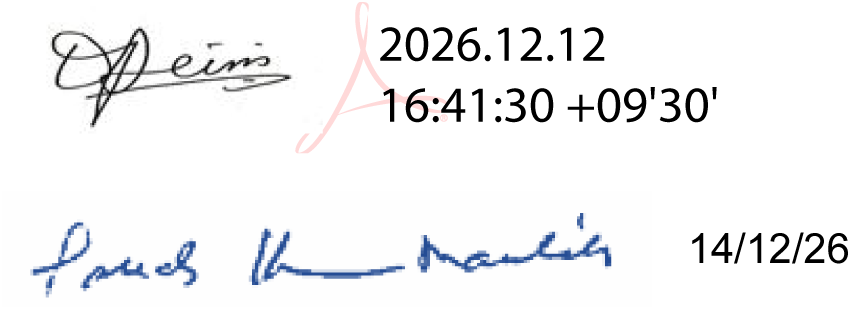

Professor Pallab K. Maulik

## 3 Introduction

## 3.1 Purpose of this document

This statistical analysis plan (SAP) describes the statistical methods and data presentations to be used in the analysis and presentation of data from ANUMATI 2.0 study. This document is based on Version 6 of the ANUMATI 2.0 protocol dated 09/07/2025, which was subsequently published in *Trials*^1^. This SAP describes the final analyses for the evaluation of the intervention at 12 months post-randomization. Health economic modelling is outside the scope of this SAP. The document was finalised before database lock and unblinding.

### 3.2 Study synopsis

ANUMATI 2.0 aims to evaluate the clinical effectiveness of two community-based implementation strategies for delivering a Life Skills Education Programme (LSEP) among older adolescents aged 15– 19 years living in slums in New Delhi and Hyderabad/Secunderabad who are at high risk of depression and/or suicide/self-harm. The primary hypothesis is that LSEP delivered either through in-person sessions or through social media will reduce depressive symptoms at 12 months compared with enhanced usual care. Secondary hypotheses are that LSEP will improve quality of life, resilience, suicidal ideation, and tobacco and alcohol use outcomes.

### 3.3 Changed outcome hierarchy from the published protocol

Three groups of secondary outcomes in the protocol are now exploratory. Physical activity (MET-minutes/week and meeting ≥600 MET-minutes/week) was reclassified because the intervention primarily targets mental health and resilience, and the GPAQ was difficult to administer to adolescents. ASSIST scores for substances other than tobacco and alcohol were reclassified because low prevalence of use was expected. The overall WHOQoL-BREF score was replaced by items Q1 and Q2 because the WHOQoL-BREF defines no total score. These changes were made before database lock and unblinding.

## 4 Study methods

### 4.1 Trial design

This is a three-arm parallel cluster randomised controlled trial conducted in slum communities in two geographical locations: New Delhi and Hyderabad/Secunderabad. The unit of randomisation is the slum cluster. Throughout this document, the term “cluster” refers to a slum cluster.

### 4.2 Eligibility

#### 4.2.1 Cluster eligibility

Non-contiguous clusters within a radius of 60 km from the field office and not sharing common market were selected in both cities, New Delhi and Hyderabad/Secunderabad.

#### 4.2.2 Participant inclusion criteria

All consenting adolescents in the age group of 15-19 years were eligible for screening for stress, depression and increased risk of self-harm/suicide to identify high-risk adolescents. To be eligible for inclusion in the study, participants must have the following:

1. A score of ≥10 on the Patient Health Questionnaire-9 items (PHQ-9) and/or a positive response (score ≥ 2) to the suicide risk question on the PHQ-9. Such individuals will be hereafter referred to as ‘screen positive’.
2. Willingness to attend in-person life skill sessions twice a month if allocated to the in-person arm.
3. Access to a smart phone/device and willingness to spend 10 to 15 min a week accessing the ANUMATI 2.0 Instagram/Facebook page if allocated to the social media arm.

#### 4.2.3 Participant exclusion criteria

1. Adolescents with severe ill-health that would prevent them from giving consent or participating in the study.
2. Adolescents or their guardians who do not provide informed written consent.
3. Adolescents who are temporary residents of the slums.

The implementation team ensured reasonable accommodation of adolescents who manifest physical or mental impairment and field investigators were provided training in line with the Guidelines on Disability Inclusion in Research.

### 4.3 Randomization

Randomisation of 105 slum clusters was conducted in six phases. Within each phase, screening for eligibility was followed by baseline data collection and then cluster randomisation. In phases 1 to 5, nine slum clusters were randomised at each site. In phase 6, nine slum clusters were randomised in New Delhi and six in Hyderabad/Secunderabad.

Slum clusters within each site were randomly allocated in a 1:1:1 ratio to in-person LSEP, social media-delivered LSEP, or enhanced usual care (35 slum clusters per study arm). In each phase within each site, covariate-constrained randomisation was conducted using the following cluster level covariates derived based on recruited adolescents in each slum cluster: (i) mean PHQ-9 score, (ii) % male, (iii) % who reported life in the 2 weeks being ‘good’ or ‘very good’ on the Quality of Life Brief Version (WHOQoL BREF) survey, (iv) mean suicidal ideation attributes scale (SIDAS) score, and (v) % of screened adolescents who were screen-positive (screening continued until 25 screen-positive adolescents were identified, so this measure is inversely related to the number of individuals who needed to be screened to identify 25 screen-positive adolescents). After generating all possible allocation schemes, balance for each allocation scheme was assessed using minimum Kruskal-Wallis p-value across the five covariates, and a threshold of 0.3 was used to identify a list of schemes with acceptable balance^2^. An allocation scheme was then randomly selected from this list. In phases 2 to 6, allocation of clusters in previous phases was accounted for while assessing balance.

### 4.4 Sample size

A total of 105 slum clusters were recruited into the study (35 per study arm) with 25 adolescents recruited per cluster (2625 adolescents). In New Delhi, 54 slum clusters were selected (18 in each arm), while in Hyderabad/Secunderabad, 51 slum clusters were selected (17 in each arm). Assuming a parallel cluster design with a baseline measure, this sample size provided at least 90% power to detect a standardised mean difference ≥ 0.25 between in-person arm and control arm or social media arm and control arm, assuming an intra-class correlation coefficient of 0.13, cluster auto correlation of 0.87, individual auto correlation of 0.26, a two-sided significance level of 0.025 (to account for two main comparisons), and a 20% loss to follow-up over 12 months. Assuming a mean score of 5.1 (SD = 5.3) in the control arm and 3.8 (SD = 4.8) in the intervention arm (estimates are from another study in adolescents^3,4^) resulted in a standardised mean difference of around 0.25. The sample size was calculated using a web-based tool, the Shiny CRT Calculator^5^.

### 4.5 Framework

The superiority of the intervention groups relative to the control group will be evaluated for the primary, secondary and exploratory outcomes.

### 4.6 Statistical interim analysis and stopping guidance

A formal interim analysis for safety was conducted in accordance with the protocol after 6-month follow-up data had been completed for participants recruited in Phases 1, 2, and 3.

The interim analysis focused on suicide risk at 6 months, defined as a binary outcome taking the value 1 if the participant had a suicide risk score ≥2 and 0 otherwise. Suicide risk at 6 months was analysed using a mixed-effects logistic regression model, including baseline PHQ-9 score and intervention arm (Arms 1, 2, and 3) as fixed effects and a random intercept for cluster.

For each intervention-versus-control comparison, Wald Z statistics were used to assess evidence of harm. Consistent with the protocol, a one-sided Haybittle–Peto stopping boundary was applied, whereby a Z statistic ≥3.0 (equivalently, a one-sided p-value <0.0013) indicating an increased risk of suicide in an intervention arm relative to the control arm would constitute strong evidence of harm and would trigger consideration of early trial termination.

The Data and Safety Monitoring Board (DSMB) reviewed the interim analysis results at its meeting on 2 February 2026. The DSMB recommended that the trial continue as planned.

### 4.7 Timing of final analysis

Final analysis for all outcomes will be conducted after 12-month intervention is completed.

### 4.8 Timing of outcome assessment

The following table shows the timing of the assessment that will be used to define the primary, secondary and exploratory outcomes.

| **Outcome** | **Baseline** | **6th month** | **12th month** |
|---|---|---|---|
| PHQ-9 score | ☑ | ☑ | ☑ |
| Physical Health,<br>Psychological health,<br>Social relationship, and<br>Environment<br>(WHOQoL-BREF tool) | ☑ | ☑ | ☑ |
| SIDAS score | ☑ | ☑ | ☑ |
| Connor-Davidson Resilience Scale -10 (CD-RISC-10) score | ☑ | ☑ | ☑ |
| Physical activity using Global Physical Activity Questionnaire (GPAQ) | ☑ | ☑ | ☑ |
| Alcohol, Smoking and Substance Involvement Screening Test (ASSIST) scores | ☑ | ☑ | ☑ |
| Number of high-contact roles,<br>Number of people in social network, and<br>Number of Embedded Networks<br>(Social Network Index (SNI) tool) | ☑ | ☒ | ☑ |

## 5 Statistical principles

### 5.1 Confidence intervals and P values

Two primary comparisons will be performed for the primary outcome: in-person intervention vs. control and social media intervention vs. control. To control the family-wise type I error rate at 5% across these comparisons, the Holm–Bonferroni procedure will be applied: the smaller of the two p-values will be tested against α/2 = 0.025, and, if significant, the remaining comparison will be tested against the full α = 0.05. Treatment effect estimates for the primary outcome will be presented with 95% confidence intervals. Both unadjusted and Holm-Bonferroni-adjusted p-values will be reported for the primary comparisons. Statistical significance for the primary outcome will be determined using the Holm–Bonferroni-adjusted p-values.

For all secondary and exploratory outcomes, no adjustment for multiplicity will be made, and treatment effect estimates will be presented with 95% confidence intervals.

### 5.2 Implementation fidelity

All participants in in-person arm are expected to participate in at least one session in all four modules (healthy living, mental health and well-being, substance use, and suicide) and those in social media arm are expected to view or engage with any of the uploaded content (post, quiz, poll, challenge, etc.).

For the in-person arm, for each module the number and percentage of participants attending at least one session in the module will be presented. The number and percentage of participants attending ≥1 session in all four modules will also be reported. For the social media arm, the number and percentage of participants who viewed or engaged with any uploaded content will be presented. Additional summaries of engagement metrics will be reported as outlined in the section *Implementation Fidelity*.

### 5.3 Analysis populations

All primary and secondary analyses will be based on the intention-to-treat (ITT) principle, whereby participants will be analysed according to the intervention group assigned to their slum cluster, regardless of adherence to the allocated intervention. The intention will be to include all randomized participants who have not withdrawn consent for data use. However, participants without any post-baseline outcome data will get dropped from analysis. The effect of missing data will be assessed through sensitivity analyses, including imputation-based approaches, as described in Section 7.3. ‘Per-protocol’ and ‘as-treated’ analyses are not part of the main analyses. If considered scientifically justified, these analyses may be conducted as secondary analyses and reported in separate publications.

## 6 Trial population

### 6.1 Recruitment

CONSORT diagram comprising the number of randomised slums and the number of adolescents screened and recruited in them and followed-up at 6- and 12-months will be presented by arm.

### 6.2 Withdrawal/lost to follow-up

All withdrawals/lost to follow-up will be listed.

### 6.3 Baseline characteristics

Participants will be described with respect to their background characteristics such as age, sex, education, marital status, occupation, history of mental disorders, family history of any mental health illness, use of social media, and slum adversities will be presented separately for the three arms. Categorical data will be summarised by numbers and percentages. Continuous data will be summarised by mean, SD, median, IQR, and range. Tests of statistical significance will not be undertaken for baseline characteristics.

Slum cluster-level characteristics - covariates that were used in covariate-constrained randomization and other key covariates including slum adversity, will be presented for the three arms.

## 7 Analysis

### 7.1 Outcome definitions

For all outcomes, the primary comparisons will be between each intervention arm and the control arm. Direct comparisons between the two intervention arms will also be conducted for the primary and secondary outcomes; these comparisons will be exploratory in nature and will be reported as part of additional analyses. The following table lists the outcomes, time points, summary statistic and effect measures.

| Outcome | Time point | Statistic | Effect measure |
|---|---|---|---|
| Primary |  |  |  |
| PHQ-9 score | 12 months | Mean | Mean difference |
| Secondary |  |  |  |
| PHQ-9 score | 6 months | Mean | Mean difference |
| Remission (PHQ-9 score <5 and item 9 score <2) | 6 and 12 months | Proportion | Odds ratio |
| WHOQoL-BREF domain scores (physical, psychological, social relationships, environment; each reported separately) | 6 and 12 months | Mean | Mean difference for each domain |
| SIDAS score | 6 and 12 months | Mean | Mean difference |
| CD-RISC-10 score | 6 and 12 months | Mean | Mean difference |
| ASSIST score for tobacco and for alcohol (each reported separately) | 6 and 12 months | Mean | Mean difference |
| Exploratory |  |  |  |
| WHOQoL-BREF Q1: overall perception of quality of life | 6 and 12 months | Proportion in each response category | Common (proportional) odds ratio |
| WHOQoL-BREF Q2: overall perception of health | 6 and 12 months | Proportion in each response category | Common (proportional) odds ratio |
| Metabolic equivalents (METs) per week | 6 and 12 months | Mean | Mean difference |
| Meeting WHO physical activity recommendation (≥600 METs/week) | 6 and 12 months | Proportion | Odds ratio |
| ASSIST scores for cannabis, cocaine, ATS, sedatives, hallucinogens, opioids, other (each reported separately; only if ≥5% use at baseline) | 6 and 12 months | Mean | Mean difference |
| Social network index (domains: number of high-contact roles, number of people in social network, and number of Embedded Networks) | 12 months | Mean | Mean difference |

### 7.2 Analyses methods

#### 7.2.1 Analyses of primary outcomes

##### 7.2.1.1 Estimand

Estimand for the primary outcome: The primary estimand is the participant-average effect of assignment to the intervention compared with control on PHQ-9 score at 12 months among older adolescents (15– 19 years) with or at high risk of depression who are living in slums in Indian cities. The summary measure is mean difference. Intercurrent events related to withdrawal, cluster closure, participant migration, and non-adherence or any other changes in intervention receipt will be handled using treatment policy strategy, that is, participants will be analysed according to the intervention assigned to the participant’s cluster, irrespective of individual-level intervention receipt or adherence. The primary analysis will estimate a conditional/cluster-specific treatment effect using repeated measures linear mixed model, accounting for slum clusters.

##### 7.2.1.2 Main analysis

The PHQ-9 score will be analysed at the individual participant level using a repeated measures linear mixed model,^6^ estimated using restricted maximum likelihood. The outcome (dependent variable) will include the PHQ-9 score at 6 and 12 months (primary assessment time). Fixed effects will include the intervention group, time point (6 or 12 months), the intervention-by-time point interaction, the baseline PHQ-9 score, phase/batch (1 to 6), and site. Baseline PHQ-9 is included as an important prognostic factor for subsequent PHQ-9 score, while phase/batch and site are included because these variables were used to constrain the randomisation.^7,8^ To model within-cluster correlation, a random effect for cluster will be included. Correlations between repeated measures on the same participant will be handled by specifying that residual errors are correlated and will be modelled using unstructured covariance.

The primary inference for the two pre-specified primary contrasts (in-person arm vs. control, and social media arm vs. control) at 12 months will use the Holm-Bonferroni step-down procedure to control the family-wise type I error rate at a two-sided α = 0.05. For both contrasts, the effect will be estimated as the adjusted mean difference at 12 months together with its 95% confidence interval. The same model will be used to derive the effect of the intervention on PHQ-9 at 6 months (secondary outcome).

This analysis will include all participants with a baseline PHQ-9 score and at least one post-baseline PHQ-9 score. This main analysis model is valid under the assumption that data are missing at random. Sensitivity analyses which make different assumptions about the missing data mechanism are described in Section 7.3.

#### 7.2.2 Analyses of secondary outcomes

##### 7.2.2.1 PHQ-9 score at 6 months and other scores at 6 and 12 months

Mean difference in PHQ-9 at 6 months will be estimated from the same model described above for the primary outcome in section 7.2.1.2. The effect will be reported at the nominal two-sided significance level of 0.05, with the corresponding 95% confidence interval.

Other scores – WHOQoL-BREF domain scores (physical health, psychological health, social relationships and environment scores), SIDAS score, CD-RISC-10 score, ASSIST score for tobacco, and ASSIST score for alcohol will be analysed following the same approach as outlined for PHQ-9 score. The derivation of these scores is outlined in Appendix 1.

The effect of the intervention (in-person arm vs. control and social media arm vs. control) will be estimated as the adjusted mean difference, together with the corresponding 95% confidence interval, at 6 and 12 months. As these are secondary outcomes, no adjustment for multiplicity will be made, and only treatment effect estimates and 95% CI will be reported. These analyses will include all participants with a baseline score and at least one post-baseline score.

##### 7.2.2.2 Proportion of adolescents achieving remission at 6 and 12 months

Remission status is defined as PHQ-9 score less than 5 and suicide risk score (score for suicide risk question on PHQ-9 scale) less than 2 and will be analysed as a binary outcome using mixed-effects logistic regression. The outcome (dependent variable) will be remission status (yes/no) at 6 and 12 months. As before, fixed effects will include the intervention group, the time point (6 or 12 months), the intervention-by-time point interaction, the baseline PHQ-9 score, phase/batch (1 to 6), and site. To model within-cluster correlation, a random effect for cluster will be included. Correlations between repeated measures on the same subject will be handled by including a random effect for participant nested within cluster. If this model does not converge due to the participant-level random effect, remission status at 6 and 12 months will be analysed separately using mixed-effects logistic regression models with a random intercept for cluster. The effect of the intervention (in-person arm vs. control and social media arm vs. control) will be estimated as the adjusted odds ratio together with the 95% confidence interval, at 6 and 12 months.

#### 7.2.3 Analyses of exploratory outcomes

##### 7.2.3.1 Overall perception of quality of life (first question in WHOQoL-BREF tool) and health (second question in WHOQoL-BREF tool) at 6 and 12 months

We describe the method for quality of life and will follow the same approach for self-rated overall health. The outcome will be analysed as ordinal using a mixed-effects cumulative logit (proportional odds) model. The outcome (dependent variable) will include the quality-of-life category at 6 and 12 months. Fixed effects will include the intervention group, the time point (6 or 12 months), the intervention-by-time point interaction, the baseline score, phase/batch (1 to 6), and site. To model within-cluster correlation, a random effect for cluster will be included. Correlations between repeated measures on the same participant will be handled by including a random effect for participant nested within cluster. If this model does not converge, because of the participant-level random effect, outcomes at 6 and 12 months will be analysed separately using mixed-effects cumulative logit models with a random intercept for cluster.

The proportional odds assumption (that the intervention effect is constant across all response-category thresholds) will be checked using a fixed-effects cumulative link model with the same covariates, omitting the cluster- and participant-level random effects, as a diagnostic step; current software does not support formal testing of this assumption within the full mixed-effects model. If the assumption appears violated in this diagnostic model, this will be reported as a limitation of the main analysis and interpreted alongside the pre-specified sensitivity analysis below.

The effect of the intervention (in-person arm vs. control and social media arm vs. control) will be estimated as the adjusted odds ratio, together with the corresponding 95% confidence interval, at 6 and 12 months. Assuming the categories are ordered from worse to better quality of life, an odds ratio greater than 1 indicates greater odds of being in a better quality of life category in the intervention arm compared with control. The proportional-odds assumption implies that this odds ratio is common across all cumulative category thresholds, for example, poor or better vs very poor, through to very good vs all lower categories. As a sensitivity analysis, the quality-of-life score will be treated as continuous and analysed using the same repeated-measures linear mixed model approach specified for PHQ-9 score.

##### 7.2.3.2 ASSIST scores for cannabis, cocaine, ATS, sedatives, hallucinogens, opioids, and other substances

ASSIST score for an item – cannabis, cocaine, amphetamine-type stimulants, inhalants, sedatives or sleeping pills, hallucinogens, opioids, and other drugs – will be analysed and reported separately if at least 5% participants reported consumption of that item at baseline. It will be analysed following the same approach as outlined for PHQ-9 score.

##### 7.2.3.3 Social network index

There are three domains that social network index measures-number of high-contact roles, number of people in social network and number of embedded networks by summing their respective scored questions (see appendix 1). Summary statistics for each of three domains at 12 months will be analysed using linear mixed-effects model with domain score at 12-month visit as outcome, baseline domain score, intervention arm, phase/batch (1 to 6) and site as fixed effects and cluster as random effect.

##### 7.2.3.4 METs at 6 and 12 months

METs per week at 6- and 12-months will be analysed following the same approach as outlined for PHQ-9 score. The derivation of these scores is outlined in Appendix 1.

##### 7.2.3.5 Proportion of adolescents meeting WHO recommendations of physical activity (≥600 metabolic equivalents (METs) per week) at 6 and 12-months

The proportion of adolescents meeting WHO recommendations of ≥600 METs per week at 6- and 12-months will be analysed similarly to remission (see section 7.2.2.2).

### 7.3 Missing data

The number and percentage of participants with missing PHQ-9 data at each visit (6 and 12 months) will be summarized descriptively by arm and by cluster, along with available reasons for missingness (e.g., migrated, refused, died). Baseline characteristics will be compared between participants with complete vs. incomplete follow-up PHQ-9 data, to assess whether missingness appears related to observed characteristics.

The main analysis for PHQ-9 score (a repeated-measures linear mixed model using all available data) makes valid inference under the missing at random (MAR) assumption. If more than 5% of participants have missing PHQ-9 score at 12 months, a multiple imputation (MI)-based tipping point sensitivity analysis will be performed using the approach described by Cro et al to assess the effect of missing data under the assumption that data are not missing at random (NMAR).^9^

As a starting point, we will first run an imputation model under the MAR assumption. This MAR imputation model will use fully conditional specification (FCS)^10,11^ and will include the following variables: PHQ-9 score at baseline, months 6 and 12, a variable indicating the intervention, phase/batch, site, the covariate-constrained randomization variables, and key sociodemographic and clinical baseline variables (e.g., sex, age, education, occupation and medical history). Clustering will be accommodated in the imputation model either by including cluster as a fixed categorical variable or, if feasible, by using a multilevel imputation model, consistent with the mixed-effects structure used in the primary analysis model. PHQ-9 score and other missing continuous variables will be imputed using linear regression while categorical variables will be imputed using either a logistic model (for binary variables) or a discriminant function method (for nominal variables). One hundred sets of imputed data will be created.

In tipping point analysis, the MI imputed values will be adjusted using shift (delta) parameters. There will be three delta parameters, one for each arm and applied to the imputed values in the corresponding arm. The tipping point analysis will be performed separately for the two contrasts (in-person intervention vs. control and social media intervention vs. control):

- For the in-person vs. control comparison, the delta parameters for the in-person arm and the control arm will be varied jointly over their respective pre-specified grids, allowing for scenarios in which subjects with missing values in either arm may have systematically worse outcomes than MAR would predict. The social media arm’s delta will be fixed at 0.
- For the social media vs. control comparison, the delta parameters for the social media arm and the delta for the control arm (using the same control-arm grid values as above) will be varied jointly over their respective pre-specified grids. The in-person arm’s delta will be fixed at 0.

For each combination of shift parameters within a given comparison’s grid search, the imputed values in the two relevant arms will be adjusted accordingly (imputed PHQ-9 values after adjustment should be within range 0-27), giving 100 modified-imputed datasets. The delta adjustment will be applied only to imputed PHQ-9 values at 12 months; imputed 6-month values will not be modified. The primary analysis model (section 7.2.1.2) will be fit to each of the 100 modified-imputed datasets, and the results will be pooled across datasets using Rubin’s rules. Shift parameters will be increased incrementally, generally in the direction that attenuates the estimated treatment effect, until statistical significance is lost for that comparison - defined as the 12-month treatment effect’s two-sided p-value exceeding 0.05. For the tipping-point sensitivity analysis, both primary contrasts will use a fixed significance threshold of 0.05 (rather than the data-dependent 0.025/0.05 threshold applicable under the Holm-Bonferroni procedure in the primary analysis).

We plan to apply multiple imputations to the primary outcome only. Additional imputation and/or tipping point analyses will be considered post-hoc.

### 7.4 ICC estimates at baseline and 12 months

ICC estimates at baseline and at 12 months (separately for the intervention and control groups) will be calculated for all primary and secondary outcomes. For each outcome and time point, a mixed-effects model will be fitted with the outcome measured at the respective visit as the dependent variable and a random intercept for cluster. The ICC will be estimated as the ratio of the between-cluster variance to the total variance (between-cluster variance + within-cluster/residual variance). Corresponding 95% confidence intervals will be obtained using bootstrap resampling.

### 7.5 Additional analyses

#### 7.5.1 Comparison of intervention arms

Direct comparisons between the two intervention arms (social media vs. in-person) will also be conducted for the primary, secondary outcomes. The contrast will be estimated from the same models described in Sections 7.2.1 and 7.2.2. The effect will be reported as the adjusted mean difference for continuous outcomes and the adjusted odds ratio for binary outcomes, along with 95% confidence interval.

#### 7.5.2 Adjusted analyses

The analyses described for all the primary and secondary outcomes (sections 7.2.1 and 7.2.2) will be rerun after adding the following baseline individual-level covariates: sex, age (continuous), and any mental disorder (yes/no), and cluster-level variables used for covariate-constrained randomization - mean PHQ-9 score, percent male, percent of adolescents who reported good or very good quality of life, mean SIDAS score, and percent of adolescents found positive during screening.

#### 7.5.3 Subgroup analyses

Subgroup analyses will be conducted only for the primary outcome-PHQ-9 score at 12 months, according to the following subgroups:

- Site: New Delhi vs. Hyderabad/Secunderabad
- Sex: Male vs. Female
- Smartphone ownership Yes vs. No

Analyses for each subgroup will be performed by adding the subgroup variable and its interaction with the intervention arm as fixed effects to the model described in section 7.2.1.2. For each subgroup, adjusted mean difference and 95% confidence interval for social-media-vs-control and in-person-vs-control will be presented. The results will be displayed on a forest plot including the p-values for heterogeneity corresponding to the interaction terms between the intervention arm and the subgroup variable.

#### 7.5.4 Implementation fidelity

Variables measuring exposure to the life skill education programme in in-person and social media arm will be summarized to understand the extent of exposure received by the adolescent in the two different modes of delivery. The following variables will be analysed, and descriptive summaries will be presented:

### In-person arm

1. Proportion (%) of participants exposed to no sessions
2. Proportion of participants exposed to all sessions (including refresher sessions delivered either in group/individually)
3. Average number of sessions attended per participant

### Social media arm

1. Proportion (%) of participants who engaged with social media content (liked/commented) at least once
2. Proportion (%) of participants who did not engage with social media content (liked/commented) even once
3. Average engagement per participant during the intervention (engagement refers to likes and comments)

#### 7.5.5 Disaggregated analyses, by sex and geography

All analyses will be carried out separately by sex (male and female) and geography (Delhi and Hyderabad) and will be reported either as supplementary material or in a separate paper.

## Data Availability

All data produced in the present study are available upon reasonable request to the authors

## Appendix 1: Tools and scores

### A1. PHQ-9

| **Question number** | **Question** | **Response** | **Score** |
|---|---|---|---|
|  | **Over the last 2 weeks, how often have you been bothered by any of the following problems?** | Not at all<br>Several days<br>More than half the days<br>Nearly every day | 0<br>1<br>2<br>3 |
| Q1 | Little interest or pleasure in doing things |  |  |
| Q2 | Feeling down, depressed, or hopeless |  |  |
| Q3 | Trouble falling or staying asleep, or sleeping too much |  |  |
| Q4 | Feeling tired or having little energy |  |  |
| Q5 | Poor appetite or overeating |  |  |
| Q6 | Feeling bad about yourself, or that you are a failure or have let yourself or your family down |  |  |
| Q7 | Trouble concentrating on things, such as reading the newspaper or watching television |  |  |
| Q8 | Moving or speaking so slowly that other people could have noticed? Or the opposite - being so fidgety or restless that you have been moving around a lot more than usual |  |  |
| Q9 | Thoughts that you would be better off dead or of hurting yourself in some way |  |  |

PHQ-9 score will be calculated by summing over the response values for the 9 questions.

### A2. WHOQoL-BREF

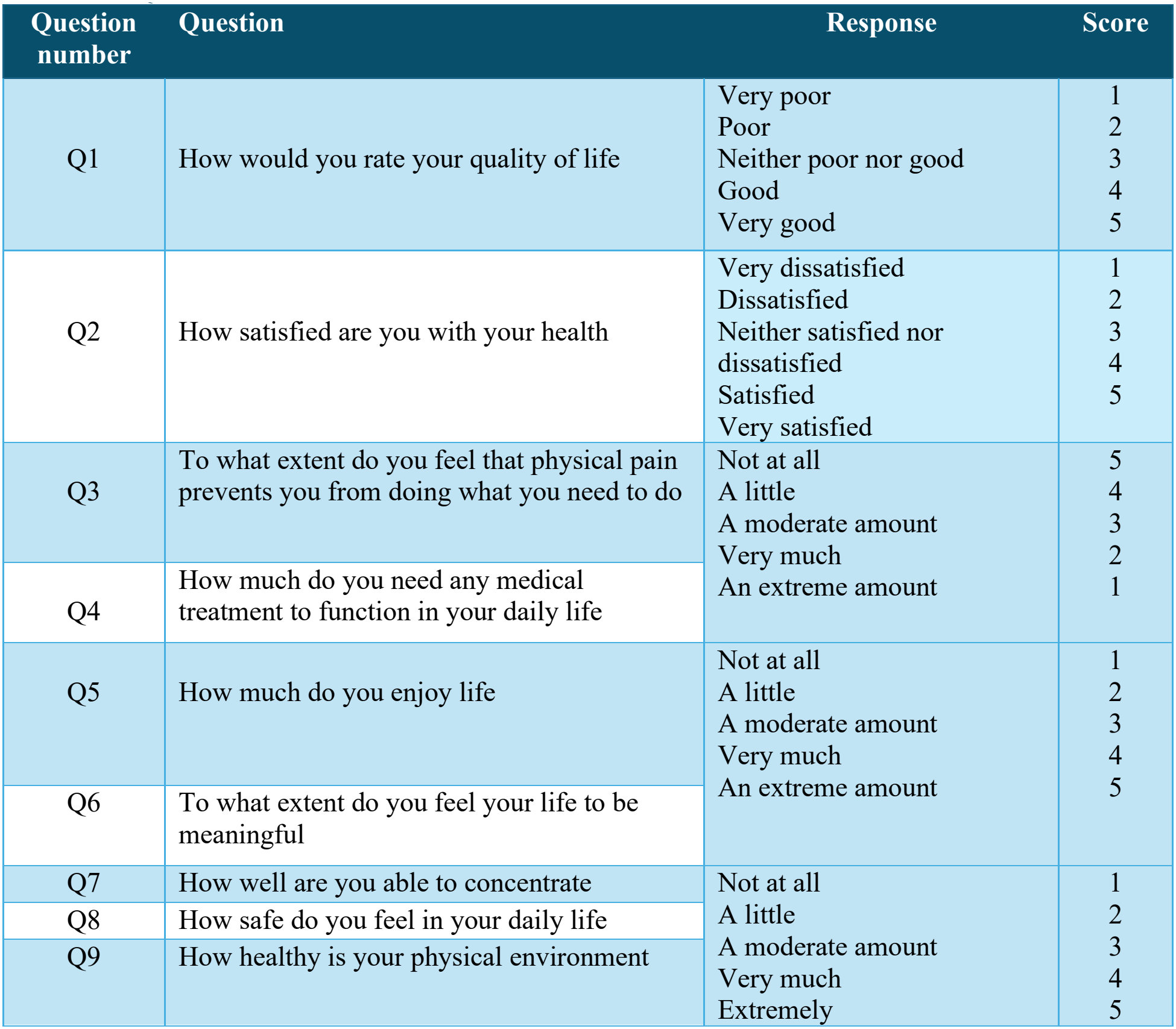
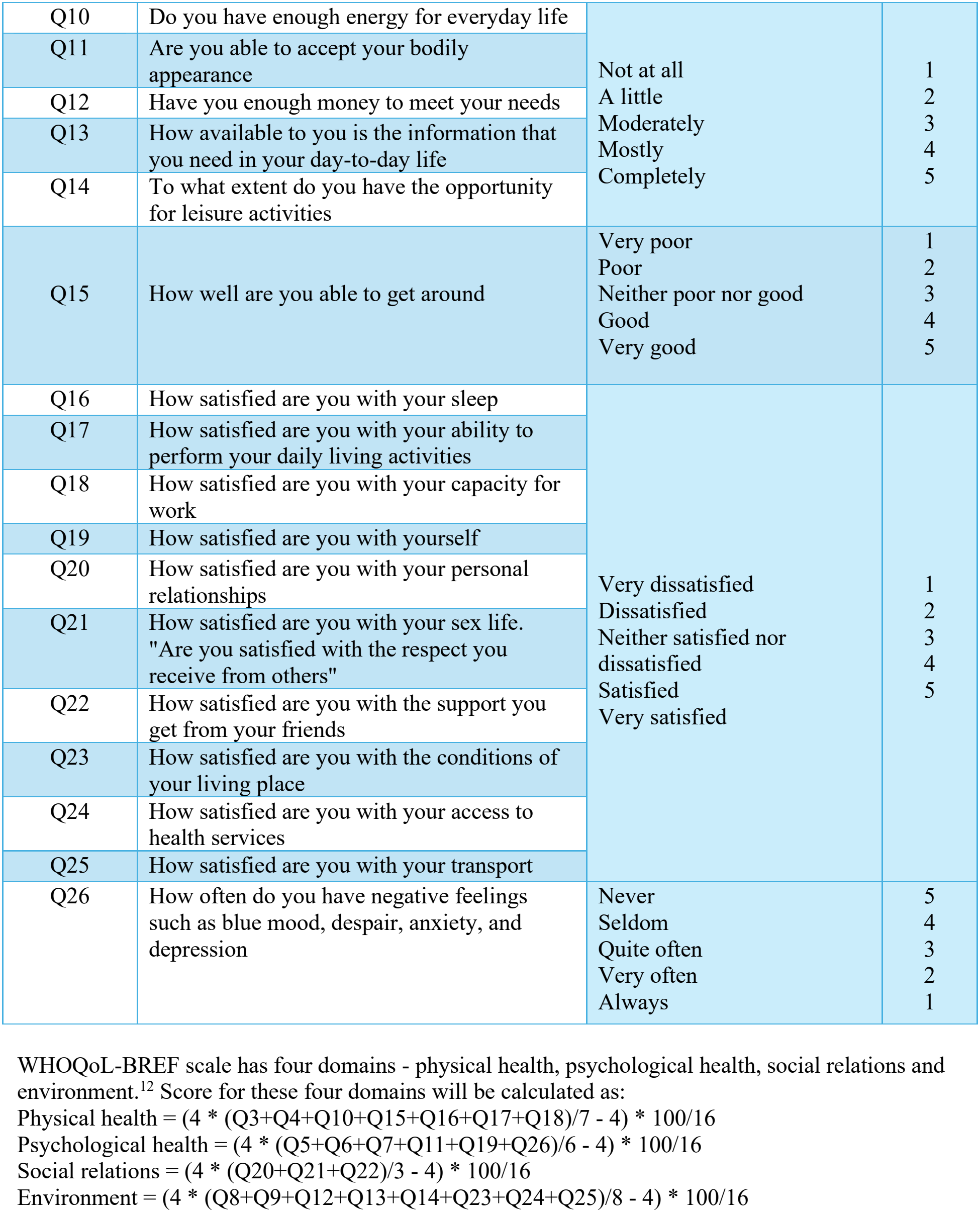

| **Question number** | **Question** | **Response** | **Score** |
|---|---|---|---|
| Q1 | How would you rate your quality of life | Very poor<br>Poor<br>Neither poor nor good<br>Good<br>Very good | 1<br>2<br>3<br>4<br>5 |
| Q2 | How satisfied are you with your health | Very dissatisfied<br>Dissatisfied<br>Neither satisfied nor dissatisfied<br>Satisfied<br>Very satisfied | 1<br>2<br>3<br>4<br>5 |
| Q3 | To what extent do you feel that physical pain prevents you from doing what you need to do | Not at all<br>A little<br>A moderate amount<br>Very much<br>An extreme amount | 5<br>4<br>3<br>2<br>1 |
| Q4 | How much do you need any medical treatment to function in your daily life |  |  |
| Q5 | How much do you enjoy life | Not at all<br>A little<br>A moderate amount<br>Very much<br>An extreme amount | 1<br>2<br>3<br>4<br>5 |
| Q6 | To what extent do you feel your life to be meaningful |  |  |
| Q7 | How well are you able to concentrate | Not at all<br>A little<br>A moderate amount<br>Very much<br>Extremely | 1<br>2<br>3<br>4<br>5 |
| Q8 | How safe do you feel in your daily life |  |  |
| Q9 | How healthy is your physical environment |  |  |
| Q10 | Do you have enough energy for everyday life | Not at all<br>A little<br>Moderately<br>Mostly<br>Completely | 1<br>2<br>3<br>4<br>5 |
| Q11 | Are you able to accept your bodily appearance |  |  |
| Q12 | Have you enough money to meet your needs |  |  |
| Q13 | How available to you is the information that you need in your day-to-day life |  |  |
| Q14 | To what extent do you have the opportunity for leisure activities |  |  |
| Q15 | How well are you able to get around | Very poor<br>Poor<br>Neither poor nor good<br>Good<br>Very good | 1<br>2<br>3<br>4<br>5 |
| Q16 | How satisfied are you with your sleep | Very dissatisfied<br>Dissatisfied<br>Neither satisfied nor dissatisfied<br>Satisfied<br>Very satisfied | 1<br>2<br>3<br>4<br>5 |
| Q17 | How satisfied are you with your ability to perform your daily living activities |  |  |
| Q18 | How satisfied are you with your capacity for work |  |  |
| Q19 | How satisfied are you with yourself |  |  |
| Q20 | How satisfied are you with your personal relationships |  |  |
| Q21 | How satisfied are you with your sex life. "Are you satisfied with the respect you receive from others" |  |  |
| Q22 | How satisfied are you with the support you get from your friends |  |  |
| Q23 | How satisfied are you with the conditions of your living place |  |  |
| Q24 | How satisfied are you with your access to health services |  |  |
| Q25 | How satisfied are you with your transport |  |  |
| Q26 | How often do you have negative feelings such as blue mood, despair, anxiety, and depression | Never<br>Seldom<br>Quite often<br>Very often<br>Always | 5<br>4<br>3<br>2<br>1 |

WHOQoL-BREF scale has four domains - physical health, psychological health, social relations and environment.<sup>12</sup> Score for these four domains will be calculated as:
Physical health = (4 \* (Q3+Q4+Q10+Q15+Q16+Q17+Q18)/7 - 4) \* 100/16
Psychological health = (4 \* (Q5+Q6+Q7+Q11+Q19+Q26)/6 - 4) \* 100/16
Social relations = (4 \* (Q20+Q21+Q22)/3 - 4) \* 100/16
Environment = (4 \* (Q8+Q9+Q12+Q13+Q14+Q23+Q24+Q25)/8 - 4) \* 100/16

### A3. SIDAS

| **Question number** | **Question** | **Response** | **Score** |
|---|---|---|---|
| Q1 | In the past month, how often have you had thoughts about suicide | Never to Always | 0 to 10 |
| Q2 | In the past month, how much control have you had over these thoughts | No control to Full control | 10 to 0 |
| Q3 | In the past month, how close have you come to making a suicide attempt | Not close at all to Made an attempt | 0 to 10 |
| Q4 | In the past month, to what extent have you felt tormented by thoughts about suicide | Not at all to Extremely | 0 to 10 |
| Q5 | In the past month, how much have thoughts about suicide interfered with your ability to carry out daily activities, such as work, household tasks or social activities | Not at all to Extremely | 0 to 10 |

SIDAS scores will be calculated as the sum of the responses in five questions.<sup>13</sup>

### A4. CD-RISC-10

| **Question number** | **Question** | **Response** | **Score** |
|---|---|---|---|
| Q1 | I am able to adapt when changes occur | Not true at all<br>Rarely true<br>Sometimes true<br>Often true<br>True nearly all the time | 0<br>1<br>2<br>3<br>4 |
| Q2 | I can deal with whatever comes my way |  |  |
| Q3 | I try to see the humorous side of things when I am faced with problems |  |  |
| Q4 | Having to cope with stress can make me stronger |  |  |
| Q5 | I tend to bounce back after illness, injury, or other hardships |  |  |
| Q6 | I believe I can achieve my goals, even if there are obstacles |  |  |
| Q7 | Under pressure, I stay focused and think clearly |  |  |
| Q8 | I am not easily discouraged by failure |  |  |
| Q9 | I think of myself as a strong person when dealing with life’s challenges and difficulties |  |  |
| Q10 | I am able to handle unpleasant or painful feelings like sadness, fear, and anger |  |  |

CD-RISC-10 score will be calculated by summing over the response values for the 10 questions.<sup>14</sup>

### A5. ASSIST

Following questions are asked for each of the following nine substances and any other substance – 1) Tobacco products (cigarettes, bidi, gutka, cigars, etc.), 2) Alcoholic beverages (beer, wine, spirits, etc.), 3) Cannabis (marijuana, pot, grass, hash, etc.), 4) Cocaine (coke, crack, etc.), 5) Amphetamine type stimulants (speed, diet pills, ecstasy, etc.), 6) Inhalants (nitrous, glue, petrol, paint thinner, etc.), 7) Sedatives or Sleeping Pills (Valium, Serepax, Rohypnol, etc.), 8) Hallucinogens (LSD, acid, mushrooms, PCP, Special K, etc.), 9) Opioids (heroin, morphine, methadone, codeine, etc.), 10) Other - specify.

| **Question number** | **Question** | **Response** | **Score** |
|---|---|---|---|
| Q1 | Substance ever consumed | No<br>Yes | 0<br>3 |
| Q2 | Substance use frequency in past 3 months | Never<br>Once or twice<br>Monthly<br>Weekly<br>Daily or almost daily | 0<br>2<br>3<br>4<br>6 |
| Q3 | Strong desire or urge to use substances in past 3 months | Never<br>Once or twice<br>Monthly<br>Weekly<br>Daily or almost daily | 0<br>3<br>4<br>5<br>6 |
| Q4 | Substance-related health, social, legal, or financial problems | Never<br>Once or twice<br>Monthly<br>Weekly<br>Daily or almost daily | 0<br>4<br>5<br>6<br>7 |
| Q5 | Failure to meet usual responsibilities due to substance use | Never<br>Once or twice<br>Monthly<br>Weekly<br>Daily or almost daily | 0<br>5<br>6<br>7<br>8 |
| Q6 | Concern expressed by others about substance use | No, never<br>Yes, in the past three months<br>Yes, but not in the past three months | 0<br>6<br>3 |
| Q7 | Failed attempts to control, reduce, or stop substance use | No, never<br>Yes, in the past three months<br>Yes, but not in the past three months | 0<br>6<br>3 |
| Q8 | Ever tried any drug by injection (non-medical use only) | No, never<br>Yes, in the past three months<br>Yes, but not in the past three months | 0<br>2<br>1 |

The total score for each substance will be calculated by summing over responses from question number 2 to 7 except tobacco, for which question number 5 will be excluded.<sup>15</sup>

### A6. GPAQ

| **Question number** | **Question** | **Response** |
|---|---|---|
|  | **Work related activities** |  |
| Q1 | Does your work involve vigorous-intensity activity that causes heavy breathing or increase in heart rate, [like heavy lifting, digging, or chopping wood] for at least 10 minutes continuously | Yes<br>No |
| Q2 | In a typical week, on how many days do you do vigorous-intensity activities as part of your work | Days (1 to 7) |
| Q3 | How much time do you spend doing vigorous-intensity activities at work on a typical day | Hours (0 to 12)<br>Minutes (0 to 59) |
| Q4 | Does your work involve moderate-intensity activity that causes small increases in breathing or heart rate [such as brisk walking, carrying light loads, cleaning, cooking, or washing clothes] for at least 10 minutes continuously | Yes<br>No |
| Q5 | In a typical week, how many days do you do moderate-intensity activities as part of your work | Days (1 to 7) |
| Q6 | How much time do you spend doing moderate-intensity activities at work on a typical day | Hours (0 to 12)<br>Minutes (0 to 59) |
|  | **Travel related activity** |  |
| Q7 | Do you walk or use a bicycle (pedal cycle) for at least 10 minutes continuously to get to places | Yes<br>No |
| Q8 | In a typical week, on how many days do you walk or bicycle for at least 10 minutes continuously to get to places | Days (1 to 7) |
| Q9 | How much time would you spend walking or bicycling for travel on a typical day | Hours (0 to 12)<br>Minutes (0 to 59) |
|  | **Sports, fitness, leisure, and recreational activities** |  |
| Q10 | Do you do any vigorous intensity sports, fitness, or recreational (leisure) activities that cause heavy breathing or increase in heart rate [like running or football], for at least 10 minutes continuously | Yes<br>No |
| Q11 | In a typical week, on how many days do you do vigorous-intensity sports, fitness or recreational (leisure) activities | Days (1 to 7) |
| Q12 | How much time do you spend doing vigorous-intensity sports, fitness, or recreational activities on a typical day | Hours (0 to 12)<br>Minutes (0 to 59) |
| Q13 | Do you do any moderate-intensity sports, fitness, or recreational (leisure) activities that cause a small increase in breathing or heart rate [such as brisk walking, cycling, or swimming] for at least 10 minutes at a time | Yes<br>No |
| Q14 | In a typical week, on how many days do you do moderate-intensity sports, fitness or recreational (leisure) activities | Days (1 to 7) |
| Q15 | How much time do you spend doing moderate-intensity sports, fitness or recreational (leisure) activities on a typical day | Hours (0 to 12)<br>Minutes (0 to 59) |
|  | **Sitting or reclining** |  |
| Q16 | How much time do you usually spend sitting or reclining on a typical day | Hours (0 to 23)<br>Minutes (0 to 59) |

METs is calculated by summing over the time spent in moderate and vigorous activities of work, travel and recreation. Time variables will be converted to minutes per day before MET-minutes/week calculation. Total Physical Activity MET-minutes/week will be calculated as (Q2 \* Q3 (in minutes) \* 8) + (Q5 \* Q6 (in minutes) \* 4) + (Q8 \* Q9 (in minutes) \* 4) + (Q11 \* Q12 (in minutes) \* 8) + (Q14 \* Q15 (in minutes) \* 4).

### A7. Social Network Index

| **Question number** | **Question** | **Response** |
|---|---|---|
| Q1 | Which of the following best describes your marital status | Currently married & living together or living with someone in a marital-like relationship<br>Never married & never lived with someone in a marital-like relationship<br>Separated<br>Divorced or formerly lived with someone in a marital-like relationship<br>Widows |
| Q2 | How many children do you have | 0, 1, 2, 3, 4, 5, 6 and 7 or more |
| Q2a | How many of your children do you see or talk to on the phone at least once every 2 weeks | 0, 1, 2, 3, 4, 5, 6 and 7 or more |
| Q3 | Are either of your parents living | Neither<br>Mother only<br>Father only<br>Both |
| Q3a | Do you see (face to face interaction) or talk on the phone to either of your parents at least once every 2 weeks | Neither<br>Mother only<br>Father only<br>Both |
| Q4 | Are either of your in-laws (or partner's parents) living | Neither<br>Mother only<br>Father only<br>Both<br>Not applicable |
| Q4a | Do you see (face to face interaction) or talk on the phone to either of your partner's parents at least once every 2 weeks | Neither<br>Mother only<br>Father only<br>Both |
| Q5 | How many siblings and other relatives (other than your spouse, parents & children) do you feel close to | 0, 1, 2, 3, 4, 5, 6 and 7 or more |
| Q5a | How many of these siblings and other relatives do you see (face to face interaction) or talk to on the phone at least once every 2 weeks | 0, 1, 2, 3, 4, 5, 6 and 7 or more |
| Q6 | How many close friends do you have (meaning people that you feel at ease with, can talk to about private matters, and can call on for help) | 0, 1, 2, 3, 4, 5, 6 and 7 or more |
| Q6a | How many of these friends do you see (face to face interaction) or talk to at least once every 2 weeks | 0, 1, 2, 3, 4, 5, 6 and 7 or more |
| Q7 | Do you belong to a church, temple, or other religious group | Yes<br>No |
| Q7a | How many members of your church or religious group do you talk to at least once every 2 weeks | 0, 1, 2, 3, 4, 5, 6 and 7 or more |
| Q8 | Do you attend any classes (school, university, technical training, or adult education) on a regular basis | Yes<br>No |
| Q8a | How many fellow students or teachers do you talk to at least once every 2 weeks (This includes at class meetings.) | 0, 1, 2, 3, 4, 5, 6 and 7 or more |
| Q9 | Are you currently employed either full or part-time | No<br>Yes, self-employed<br>Yes, employed by other |
| Q9a | How many people do you supervise | 0, 1, 2, 3, 4, 5, 6 and 7 or more |
| Q9b | How many people at work (other than those you supervise) do you talk to at least once every 2 weeks | 0, 1, 2, 3, 4, 5, 6 and 7 or more |
| Q10 | How many of your neighbors do you visit or talk to at least once every 2 weeks | 0, 1, 2, 3, 4, 5, 6 and 7 or more |
| Q11 | Are you currently involved in regular volunteer work | Yes<br>No |
| Q11a | How many people involved in this volunteer work do you talk to about volunteering-related issues at least once every 2 weeks | 0, 1, 2, 3, 4, 5, 6 and 7 or more |
| Q12 | Do you belong to any groups in which you talk to one or more members of the group about group-related issues at least once every 2 weeks? Examples include sports group, office group, NCC, Scouts & guides, NGO’s group etc. | Yes<br>No |
|  | Consider those groups in which you talk to a fellow group member at least once every 2 weeks. Please provide the following information for each such group: the name or type of group and the total number of members in that group that you talk to at least once every 2 weeks. |  |
| Q12a | Total number of group members | number |
| Q12b | Group that you talk to at least once every 2 weeks | number |

The Social Network Index will be used to calculate three summary scores: number of high-contact roles, number of people in the social network, and number of embedded networks.
Number of high-contact roles
The number of high-contact roles will be calculated by assigning a score of 0 if the respondent does not have high-contact ties in a given role and a score of 1 if they do. The total number of high-contact roles will be obtained by summing the scores across the 12 potential roles.
The following items will be included in this calculation: item 1, coded as 1 if the respondent is currently married and living with their spouse or living with someone in a marital-like relationship; items 2a, 3a, 4a, 5a, 6a, 7a, and 8a, coded as 1 if the response is greater than 0; item 9, coded as 1 if the sum of items 9a and 9b is greater than 0; item 10, coded as 1 if the response is greater than 0; item 11a, coded as 1 if the response is greater than 0; and item 12, coded as 1 if the response is greater than 0.
Number of people in social network
The number of people in the social network will be calculated as the total number of individuals with whom the respondent maintains regular contact across the 12 social roles. To prevent the social network size score from being artificially inflated by very large group memberships, responses greater than 6 for the relevant group-membership item will be recoded as 7.
The total social network size score will be calculated by summing the following: item 1, coded as 1 if the respondent is currently married and living with their spouse or living with someone in a marital-like relationship, and 0 otherwise; item 2a, using the number reported; item 3a, coded as 1 if the respondent has contact with either mother or father only and 2 if they have contact with both; item 4a, coded similarly as 1 for either mother-in-law or father-in-law only and 2 for both; items 5a, 6a, 7a, and 8a, using the number reported; item 9, calculated as the sum of items 9a and 9b; item 10, using the number reported; item 11a, using the number reported; and item 12a, using the number reported after applying the recoding rule for large values.
Number of embedded networks
The number of embedded networks will be calculated across eight domains: family, friends, church or temple, school, work, neighbours, volunteering, and groups. For each domain, the respondent will receive a score of 1 if they have at least four high-contact individuals in that domain and 0 if they do not.
The family domain will be calculated using items 1, 2a, 3a, 4a, and 5a. Because these five family roles will be combined into a single embedded network, the respondent will need to have both at least four high-contact family members and at least three high-contact family roles to receive a score of 1 for the family network. The remaining domains will be scored as follows: friends using item 6a; church or temple using item 7a; school using item 8a; work using the sum of items 9a and 9b; neighbors using item 10; volunteering using item 11a; and groups using item 12a. The total embedded networks score will be calculated by summing the binary scores across the eight domains.

## Appendix 2: Proposed tables and figures

**Fig. 1.**
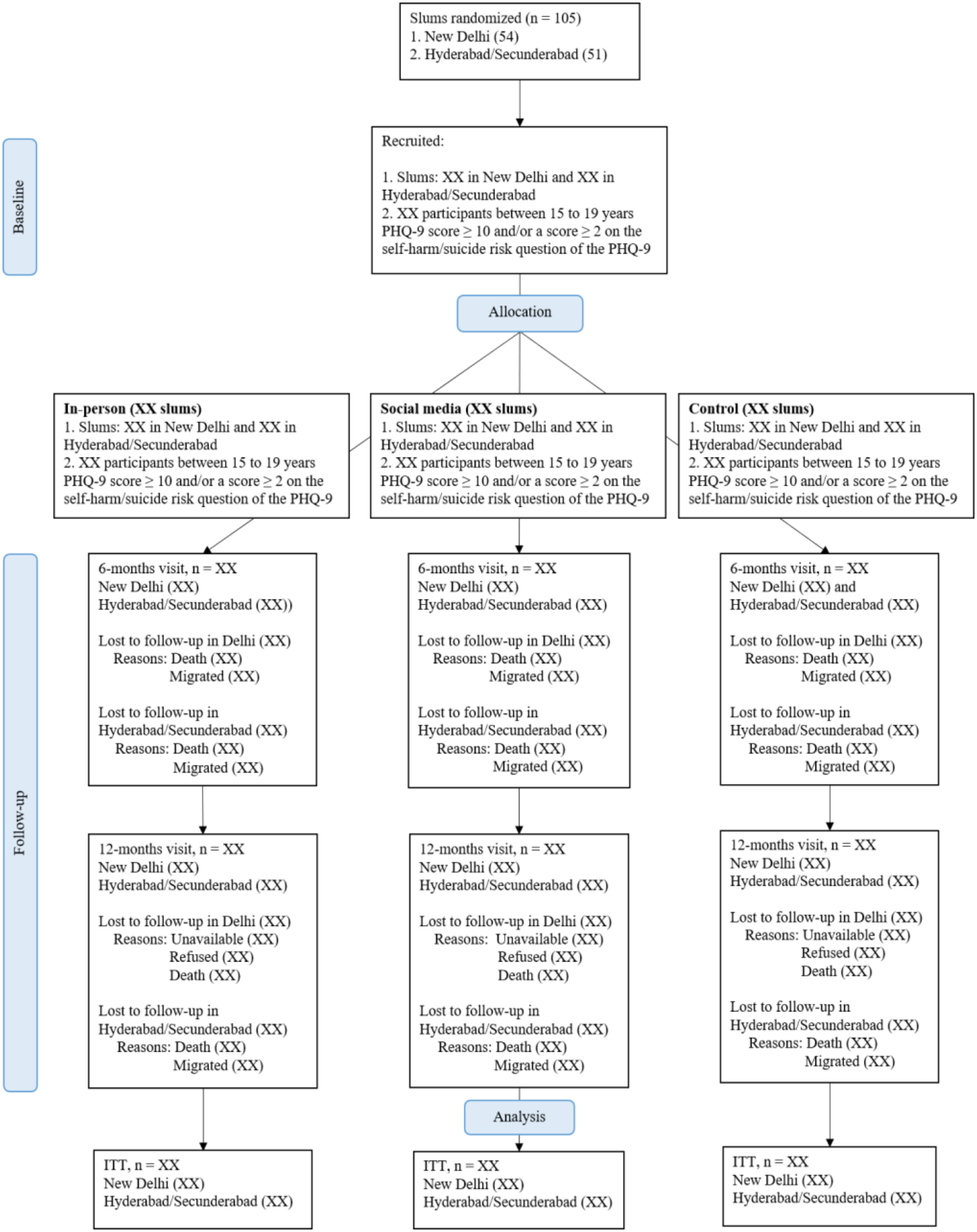
CONSORT flow diagram

**Fig. 2.** Distribution of outcomes at baseline, 6- and 12-months visit

**Fig. 3.** Forest plot for sub-group analysis of primary outcome

**Table 1.** Participant enrolment and follow-up.

|  | New Delhi | Hyderabad/ Secunderabad | Total |
|---|---|---|---|
| Screened |  |  |  |
| Screened positive*/recruited |  |  |  |
| Baseline |  |  |  |
| 6-months visit |  |  |  |
| 12-months visit |  |  |  |
| Withdrawn/lost to follow-up at 12 months |  |  |  |
| * PHQ-9 score ≥ 10 and/or a score ≥ 2 on the self-harm/suicide risk question of the PHQ-9 were included |  |  |  |

**Table 2.**
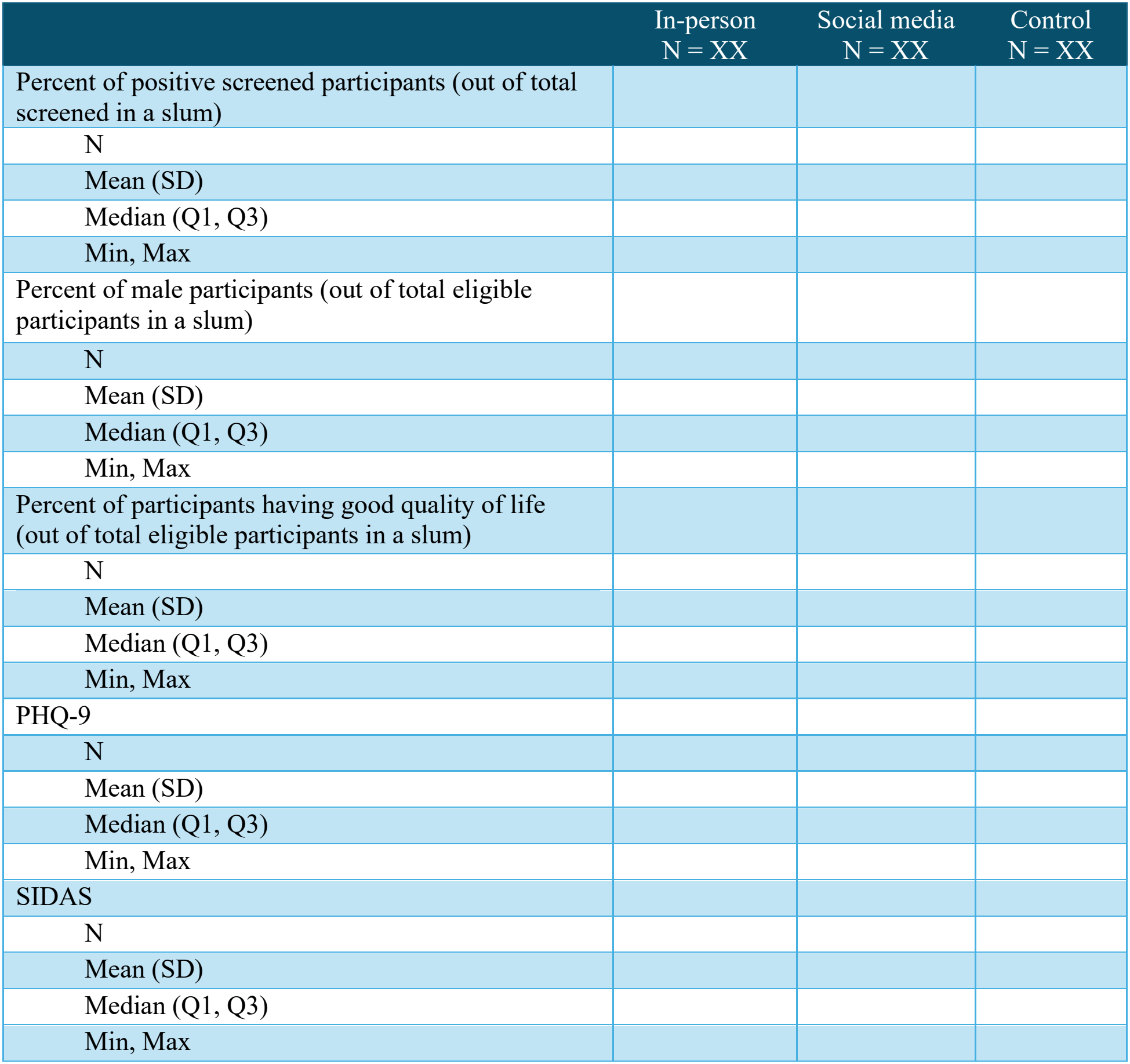
Slum level covariates.

**Table 3.** Baseline characteristics.

|  | In-person<br>N = XX | Social media<br>N = XX | Control<br>N = XX |
|---|---|---|---|
| Sex |  |  |  |
| Male |  |  |  |
| Female |  |  |  |
| Age |  |  |  |
| N |  |  |  |
| Mean (SD) |  |  |  |
| Median (Q1, Q3) |  |  |  |
| Min, Max |  |  |  |
| Marital status |  |  |  |
| Currently married |  |  |  |
| Never married |  |  |  |
| Separated |  |  |  |
| Divorced |  |  |  |
| Widows |  |  |  |
| Education |  |  |  |
| Dropout student |  |  |  |
| No schooling |  |  |  |
| Primary/Upper School (5th class to 7th class) |  |  |  |
| Secondary/Higher Secondary School |  |  |  |
| Under graduation and above (Under graduation, post-graduation, diploma/certificate course, nursing and ITI) |  |  |  |
| Occupation |  |  |  |
| Student |  |  |  |
| Unemployed |  |  |  |
| Organized sector (Government employee, private employee) |  |  |  |
| Unorganized sector (Agriculture labourer, domestic worker, manual labourer, skilled worker, vendor/trader) |  |  |  |
| Housewife |  |  |  |
| Religious leaders |  |  |  |
| Contractors |  |  |  |
| Living arrangement |  |  |  |
| Family |  |  |  |
| Relatives |  |  |  |
| Friends |  |  |  |
| Alone |  |  |  |
| Others |  |  |  |
| **History of mental disorder** |  |  |  |
| Ever diagnosed with a mental disorder |  |  |  |
| Yes |  |  |  |
| No |  |  |  |
| Treatment for mental disorder (among those who were diagnosed for mental disorder) |  |  |  |
| Yes |  |  |  |
| No |  |  |  |
| Family history of mental illness |  |  |  |
| Yes |  |  |  |
| No |  |  |  |
| **Social media usage** |  |  |  |
| Own smart phone |  |  |  |
| Yes |  |  |  |
| No |  |  |  |
| Access to smart phone (among those who didn't own a smart phone) |  |  |  |
| Yes |  |  |  |
| No |  |  |  |
| Use social media |  |  |  |
| Yes |  |  |  |
| No |  |  |  |
| Most used platform (among those who use social media) |  |  |  |
| Instagram |  |  |  |
| Facebook |  |  |  |
| YouTube |  |  |  |
| Others |  |  |  |
| Weekly activity on social media (among those who use social media) |  |  |  |
| On weekends and holidays only |  |  |  |
| All days |  |  |  |
| Time spent on social media (among those who use social media) |  |  |  |
| Up to 30min |  |  |  |
| Between half an hour to one hour |  |  |  |
| Between one hour to two hours |  |  |  |
| More than two hours |  |  |  |

**Table 4.** Slum adversity.

|  | In-person<br>N = XX | Social media<br>N = XX | Control<br>N = XX |
|---|---|---|---|
| Conflict with nearby neighbours |  |  |  |
| Yes |  |  |  |
| No |  |  |  |
| Don't know |  |  |  |
| Threatened eviction due to rent non-payment |  |  |  |
| Yes |  |  |  |
| No |  |  |  |
| Don't know |  |  |  |
| Home demolition in past year |  |  |  |
| Yes |  |  |  |
| No |  |  |  |
| Don't know |  |  |  |
| Fire-related home/lane incident causing anxiety |  |  |  |
| Yes |  |  |  |
| No |  |  |  |
| Don't know |  |  |  |
| Significant home flooding |  |  |  |
| Yes |  |  |  |
| No |  |  |  |
| Don't know |  |  |  |
| Primary household water source |  |  |  |
| Fetch water by carrying containers |  |  |  |
| Government water supplied to home |  |  |  |
| Water seller hose delivery |  |  |  |
| Private motor-pumped water to home |  |  |  |
| Water collection impacted study/work |  |  |  |
| Yes |  |  |  |
| No |  |  |  |
| Official electricity meter access |  |  |  |
| Has government electricity meter |  |  |  |
| Electricity without government meter |  |  |  |
| No electricity access |  |  |  |
| Toilet access |  |  |  |
| Individual family toilet |  |  |  |
| Shared communal toilet |  |  |  |
| Drainage condition in area |  |  |  |
| Covered |  |  |  |
| Uncovered |  |  |  |
| Household food insufficiency in past month |  |  |  |
| Yes |  |  |  |
| No |  |  |  |
| Don't know |  |  |  |

**Table 5.** Intervention fidelity.

|  |
|---|
| **In-person** |
| Proportion (%) of participants exposed to no sessions |
| Proportion (%) of participants exposed to all sessions (including refresher sessions delivered either in group/individually) |
| Average number of sessions attended per participant |
| **Social media** |
| Proportion (%) of participants who engaged with social media content (liked/commented) at least once |
| Proportion (%) of participants who did not engage with social media content (liked/commented) even once |

**Table 6.** Reasons for loss to follow-up.

|  | **New Delhi** | **Hyderabad/ Secunderabad** | **Total** |
|---|---|---|---|
| Migration |  |  |  |
| Refused |  |  |  |
| Death |  |  |  |

**Table 7.**
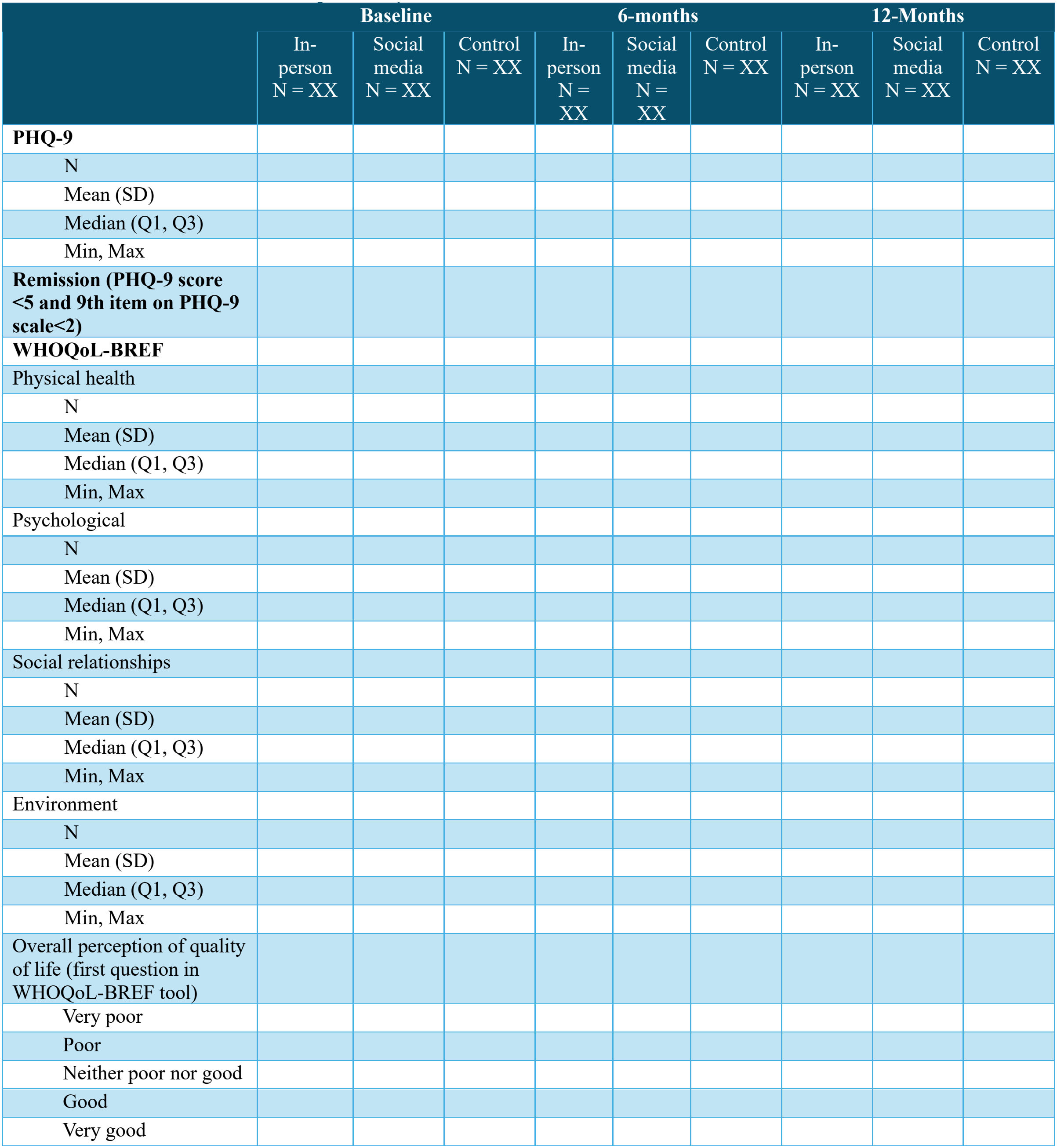
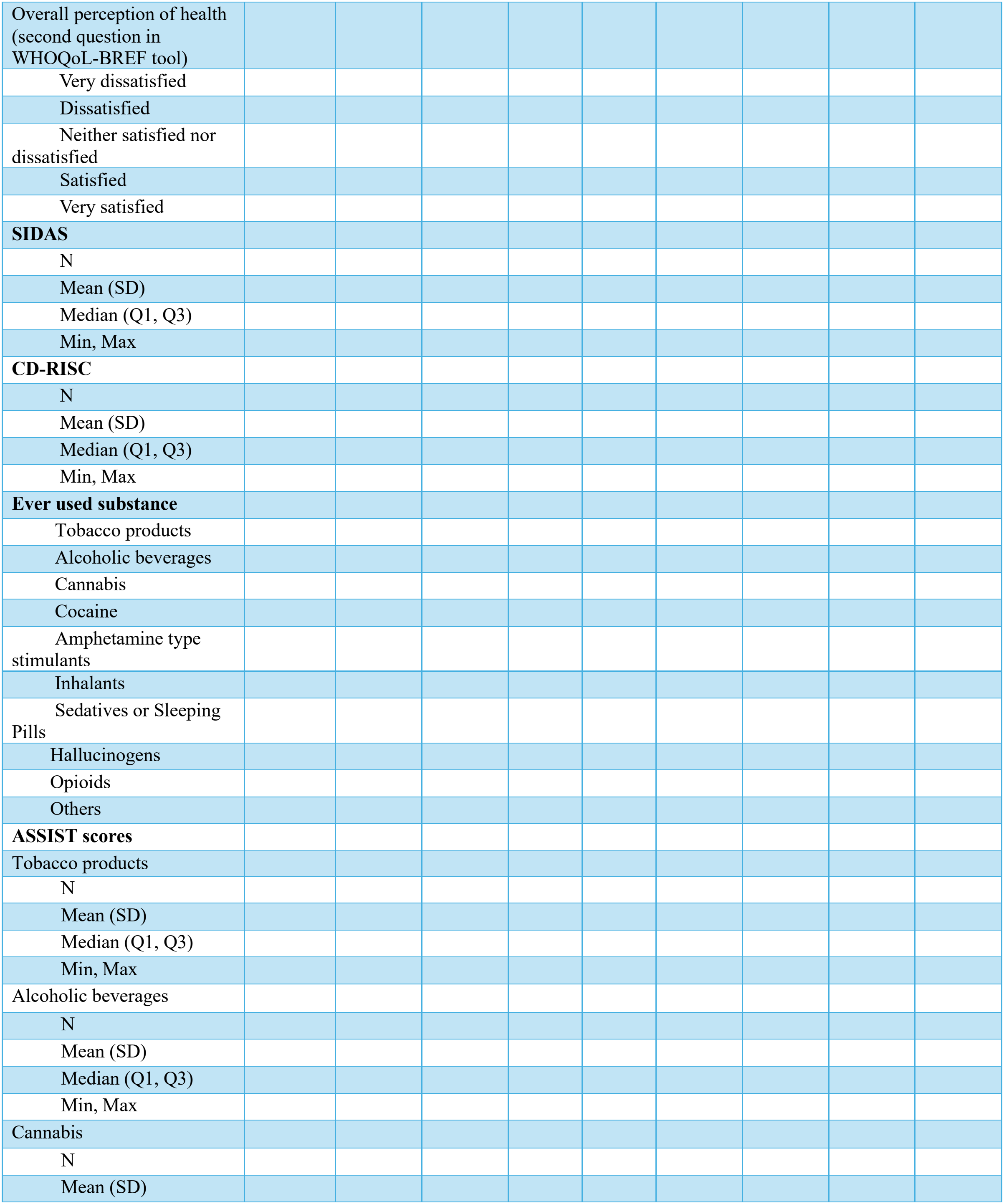
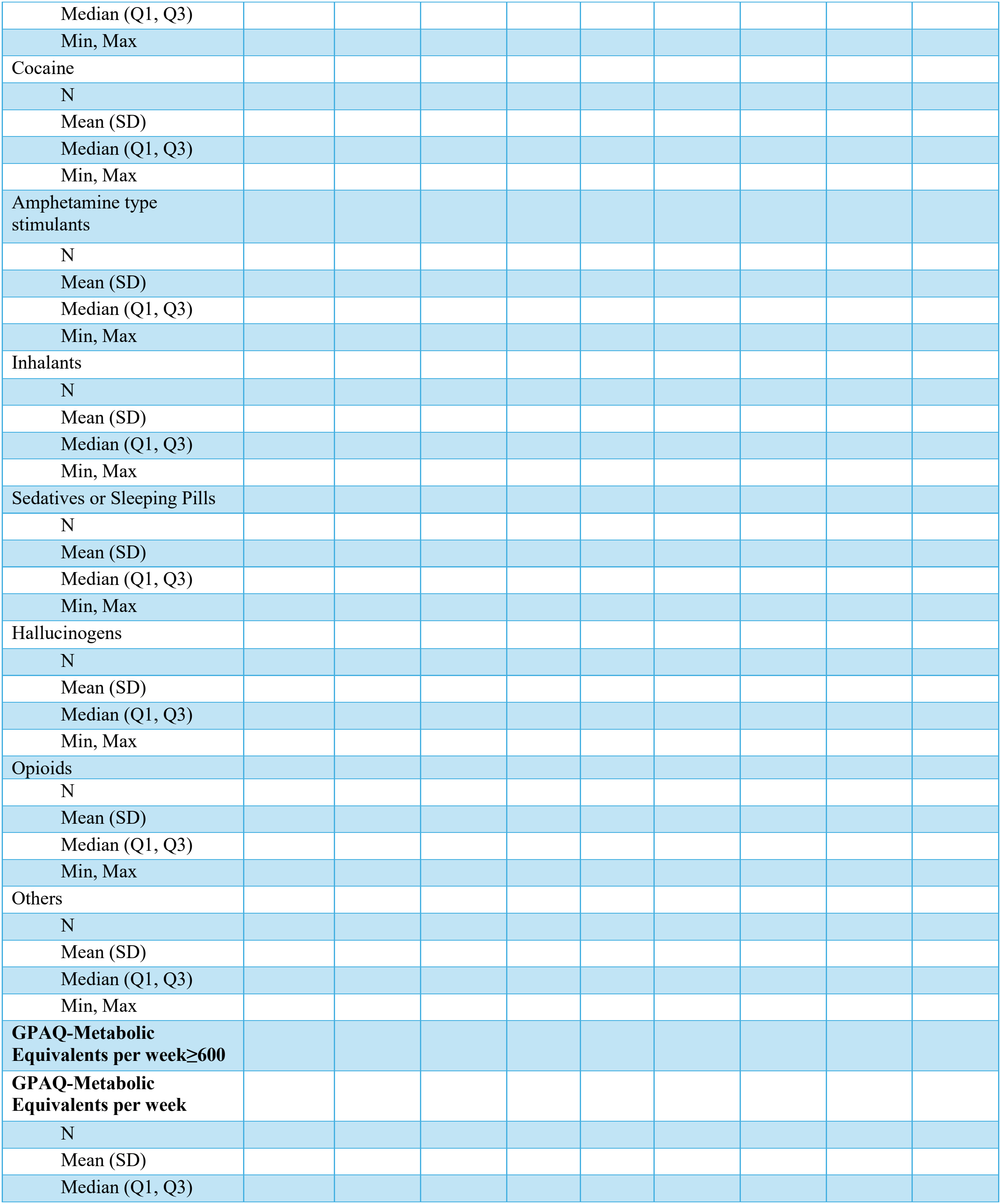
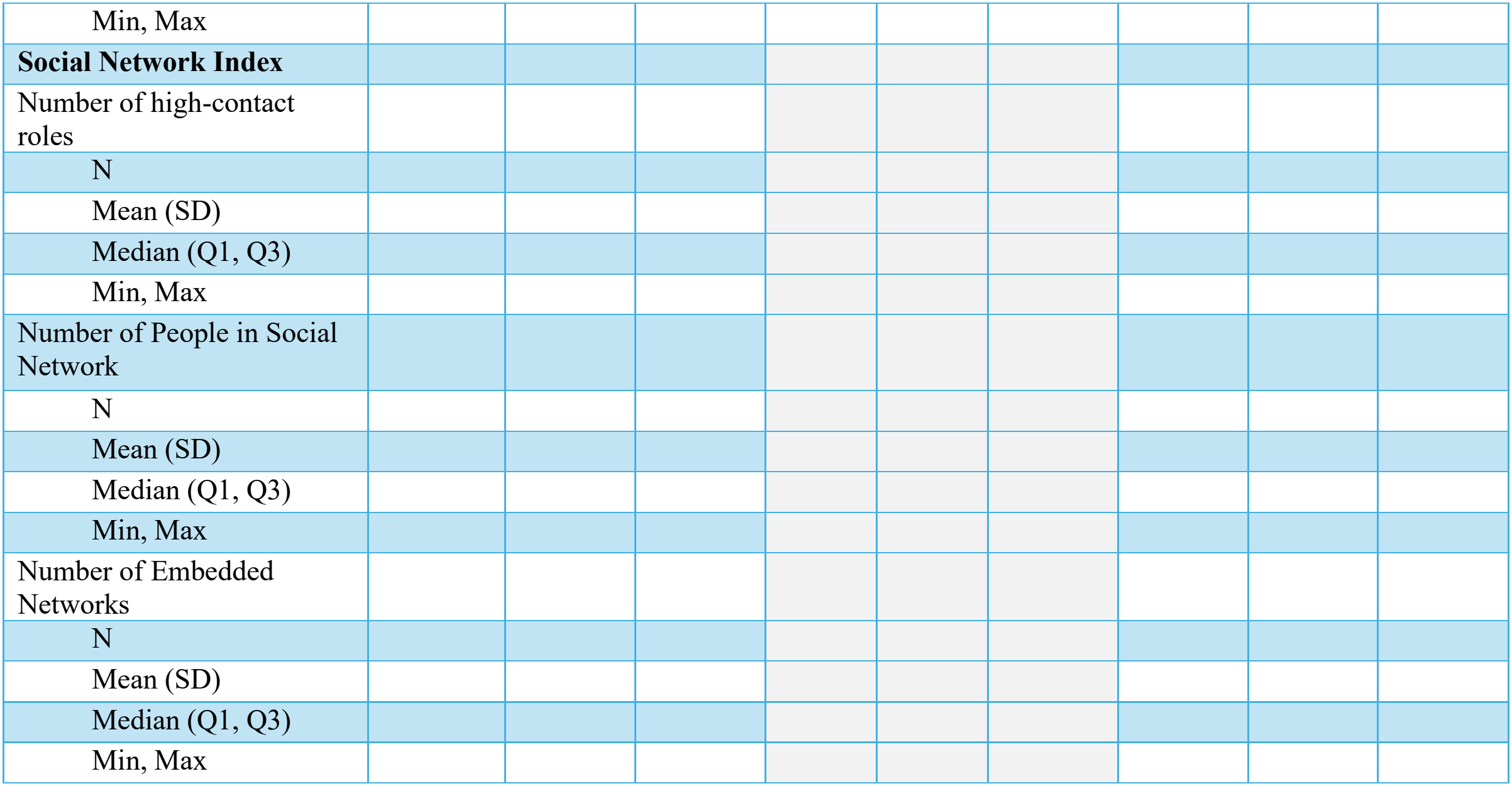
Outcome – Descriptive analysis.

**Table 8.**
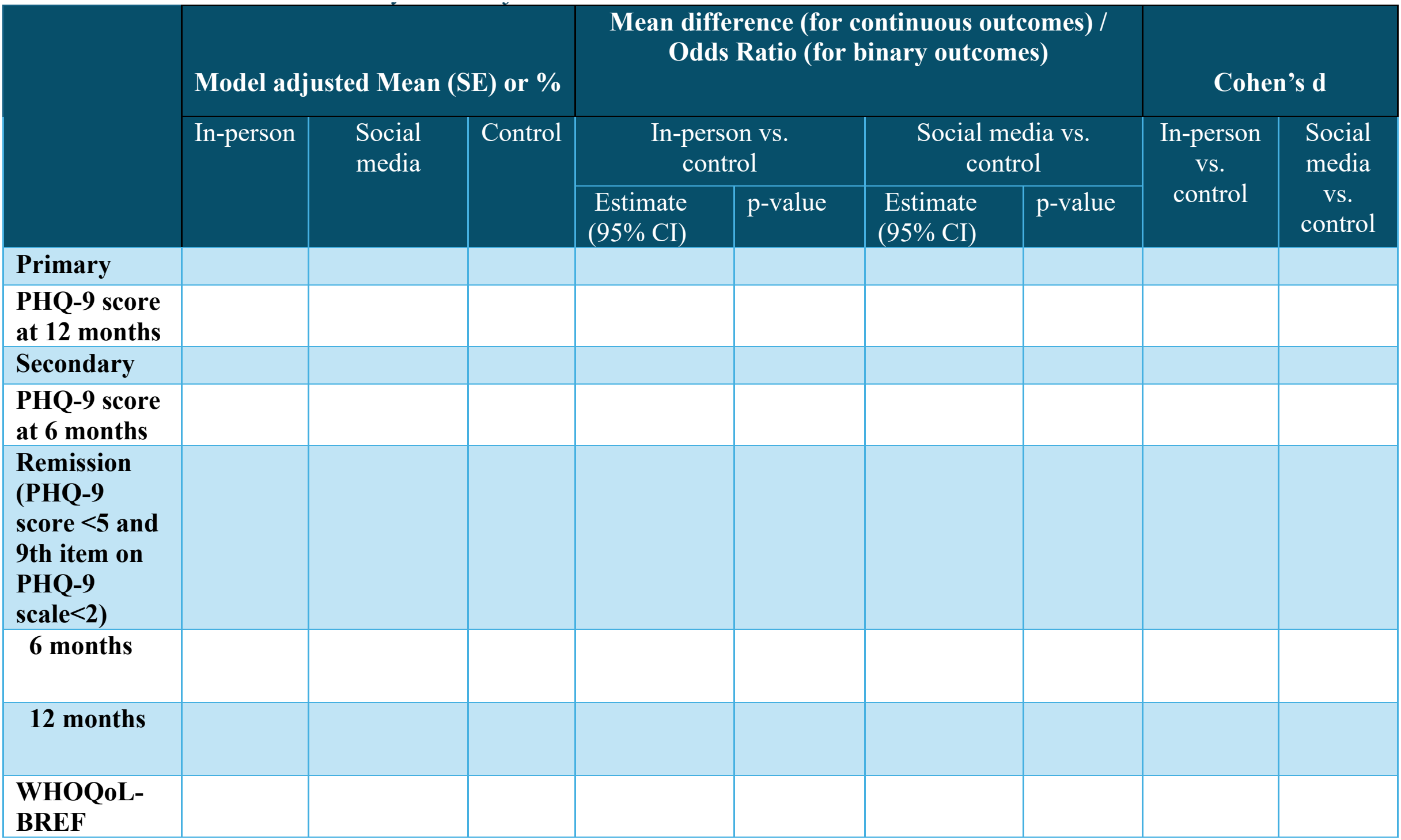
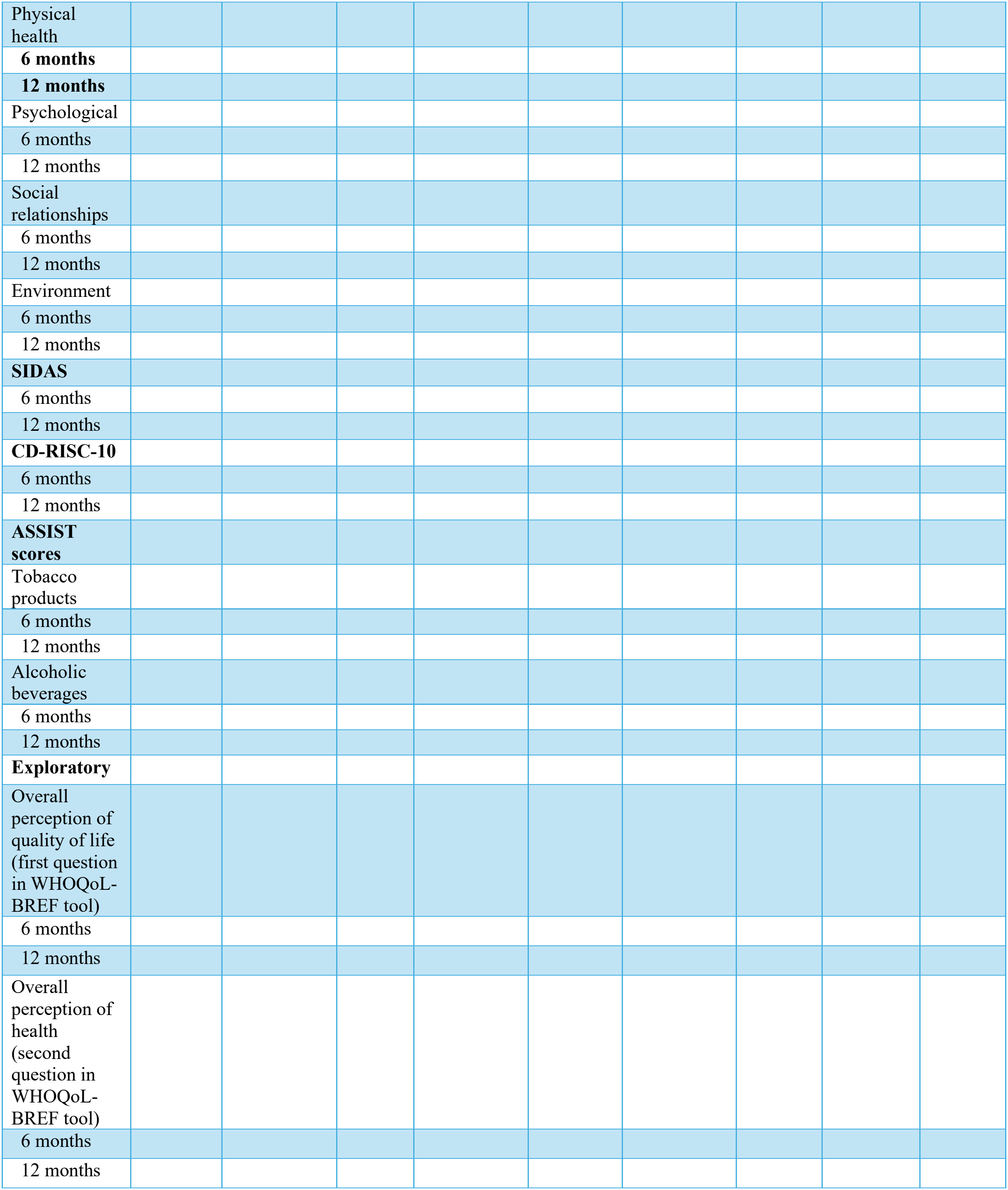
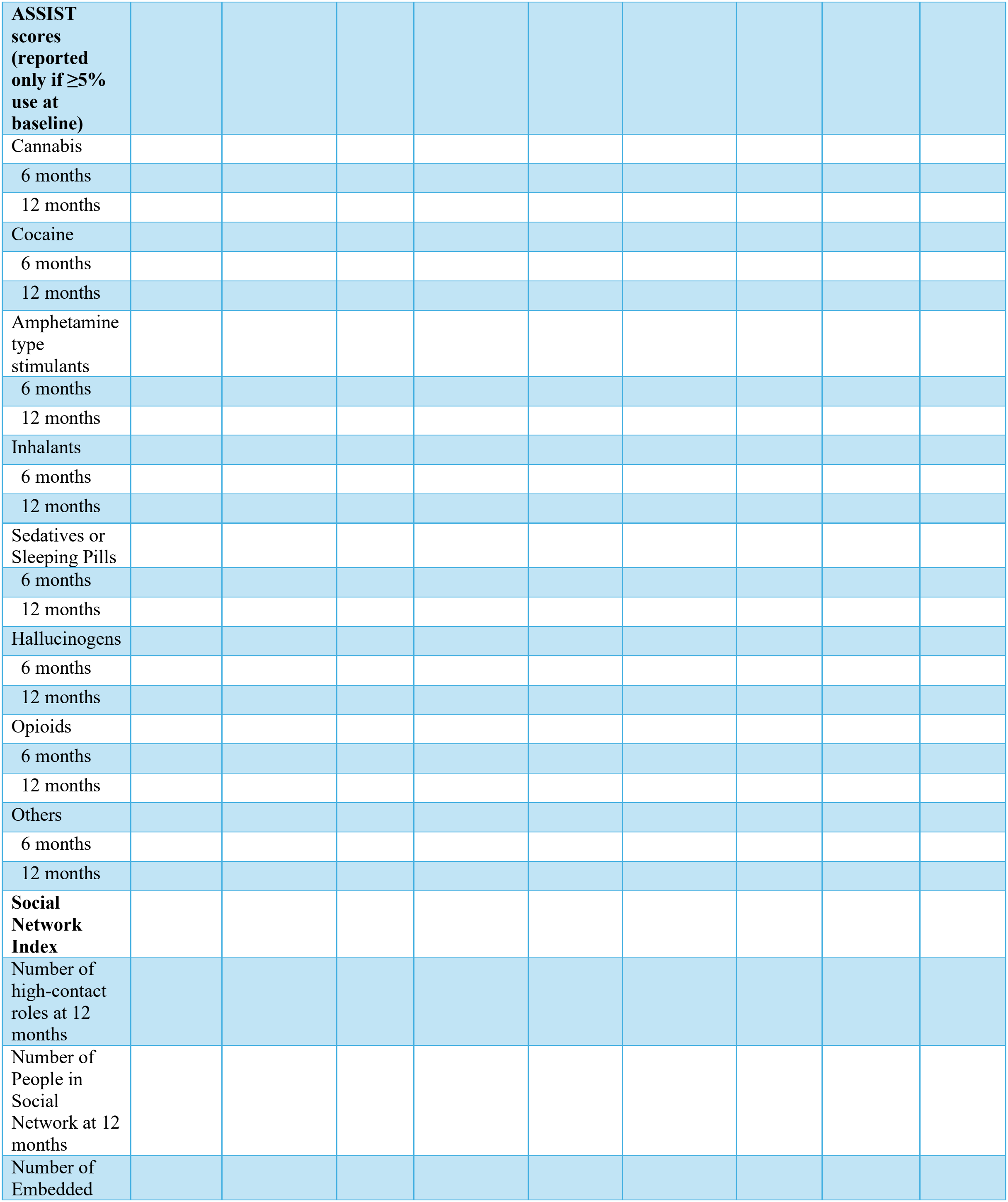
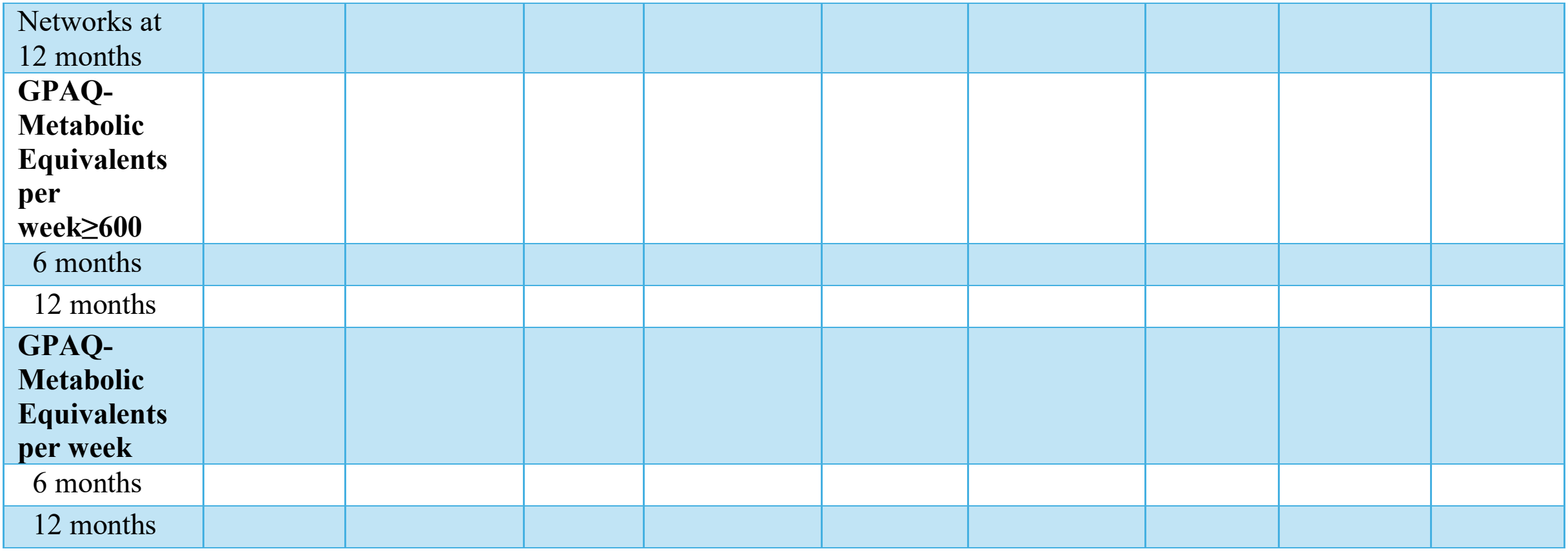
Outcome analysis-Unadjusted.

|  | **Model adjusted Mean (SE) or %** |  |  | **Mean difference (for continuous outcomes) / Odds Ratio (for binary outcomes)** |  |  |  | **Cohen’s d** |  |
|  | In-person | Social media | Control | In-person vs. control |  | Social media vs. control |  | In-person vs. control | Social media vs. control |
|  |  |  |  | Estimate (95% CI) | p-value | Estimate (95% CI) | p-value |  |  |
|---|---|---|---|---|---|---|---|---|---|
| **Primary** |  |  |  |  |  |  |  |  |  |
| **PHQ-9 score at 12 months** |  |  |  |  |  |  |  |  |  |
| **Secondary** |  |  |  |  |  |  |  |  |  |
| **PHQ-9 score at 6 months** |  |  |  |  |  |  |  |  |  |
| **Remission (PHQ-9 score <5 and 9th item on PHQ-9 scale<2)** |  |  |  |  |  |  |  |  |  |
| **6 months** |  |  |  |  |  |  |  |  |  |
| **12 months** |  |  |  |  |  |  |  |  |  |
| **WHOQoL-BREF** |  |  |  |  |  |  |  |  |  |
| Physical health |  |  |  |  |  |  |  |  |  |
| **6 months** |  |  |  |  |  |  |  |  |  |
| **12 months** |  |  |  |  |  |  |  |  |  |
| Psychological |  |  |  |  |  |  |  |  |  |
| 6 months |  |  |  |  |  |  |  |  |  |
| 12 months |  |  |  |  |  |  |  |  |  |
| Social relationships |  |  |  |  |  |  |  |  |  |
| 6 months |  |  |  |  |  |  |  |  |  |
| 12 months |  |  |  |  |  |  |  |  |  |
| Environment |  |  |  |  |  |  |  |  |  |
| 6 months |  |  |  |  |  |  |  |  |  |
| 12 months |  |  |  |  |  |  |  |  |  |
| **SIDAS** |  |  |  |  |  |  |  |  |  |
| 6 months |  |  |  |  |  |  |  |  |  |
| 12 months |  |  |  |  |  |  |  |  |  |
| **CD-RISC-10** |  |  |  |  |  |  |  |  |  |
| 6 months |  |  |  |  |  |  |  |  |  |
| 12 months |  |  |  |  |  |  |  |  |  |
| **ASSIST scores** |  |  |  |  |  |  |  |  |  |
| Tobacco products |  |  |  |  |  |  |  |  |  |
| 6 months |  |  |  |  |  |  |  |  |  |
| 12 months |  |  |  |  |  |  |  |  |  |
| Alcoholic beverages |  |  |  |  |  |  |  |  |  |
| 6 months |  |  |  |  |  |  |  |  |  |
| 12 months |  |  |  |  |  |  |  |  |  |
| **Exploratory** |  |  |  |  |  |  |  |  |  |
| Overall perception of quality of life (first question in WHOQoL-BREF tool) |  |  |  |  |  |  |  |  |  |
| 6 months |  |  |  |  |  |  |  |  |  |
| 12 months |  |  |  |  |  |  |  |  |  |
| Overall perception of health (second question in WHOQoL-BREF tool) |  |  |  |  |  |  |  |  |  |
| 6 months |  |  |  |  |  |  |  |  |  |
| 12 months |  |  |  |  |  |  |  |  |  |
| **ASSIST scores (reported only if ≥5% use at baseline)** |  |  |  |  |  |  |  |  |  |
| Cannabis |  |  |  |  |  |  |  |  |  |
| 6 months |  |  |  |  |  |  |  |  |  |
| 12 months |  |  |  |  |  |  |  |  |  |
| Cocaine |  |  |  |  |  |  |  |  |  |
| 6 months |  |  |  |  |  |  |  |  |  |
| 12 months |  |  |  |  |  |  |  |  |  |
| Amphetamine type stimulants |  |  |  |  |  |  |  |  |  |
| 6 months |  |  |  |  |  |  |  |  |  |
| 12 months |  |  |  |  |  |  |  |  |  |
| Inhalants |  |  |  |  |  |  |  |  |  |
| 6 months |  |  |  |  |  |  |  |  |  |
| 12 months |  |  |  |  |  |  |  |  |  |
| Sedatives or Sleeping Pills |  |  |  |  |  |  |  |  |  |
| 6 months |  |  |  |  |  |  |  |  |  |
| 12 months |  |  |  |  |  |  |  |  |  |
| Hallucinogens |  |  |  |  |  |  |  |  |  |
| 6 months |  |  |  |  |  |  |  |  |  |
| 12 months |  |  |  |  |  |  |  |  |  |
| Opioids |  |  |  |  |  |  |  |  |  |
| 6 months |  |  |  |  |  |  |  |  |  |
| 12 months |  |  |  |  |  |  |  |  |  |
| Others |  |  |  |  |  |  |  |  |  |
| 6 months |  |  |  |  |  |  |  |  |  |
| 12 months |  |  |  |  |  |  |  |  |  |
| **Social Network Index** |  |  |  |  |  |  |  |  |  |
| Number of high-contact roles at 12 months |  |  |  |  |  |  |  |  |  |
| Number of People in Social Network at 12 months |  |  |  |  |  |  |  |  |  |
| Number of Embedded Networks at 12 months |  |  |  |  |  |  |  |  |  |
| **GPAQ-Metabolic Equivalents per week≥600** |  |  |  |  |  |  |  |  |  |
| 6 months |  |  |  |  |  |  |  |  |  |
| 12 months |  |  |  |  |  |  |  |  |  |
| **GPAQ-Metabolic Equivalents per week** |  |  |  |  |  |  |  |  |  |
| 6 months |  |  |  |  |  |  |  |  |  |
| 12 months |  |  |  |  |  |  |  |  |  |

**Table 9.**
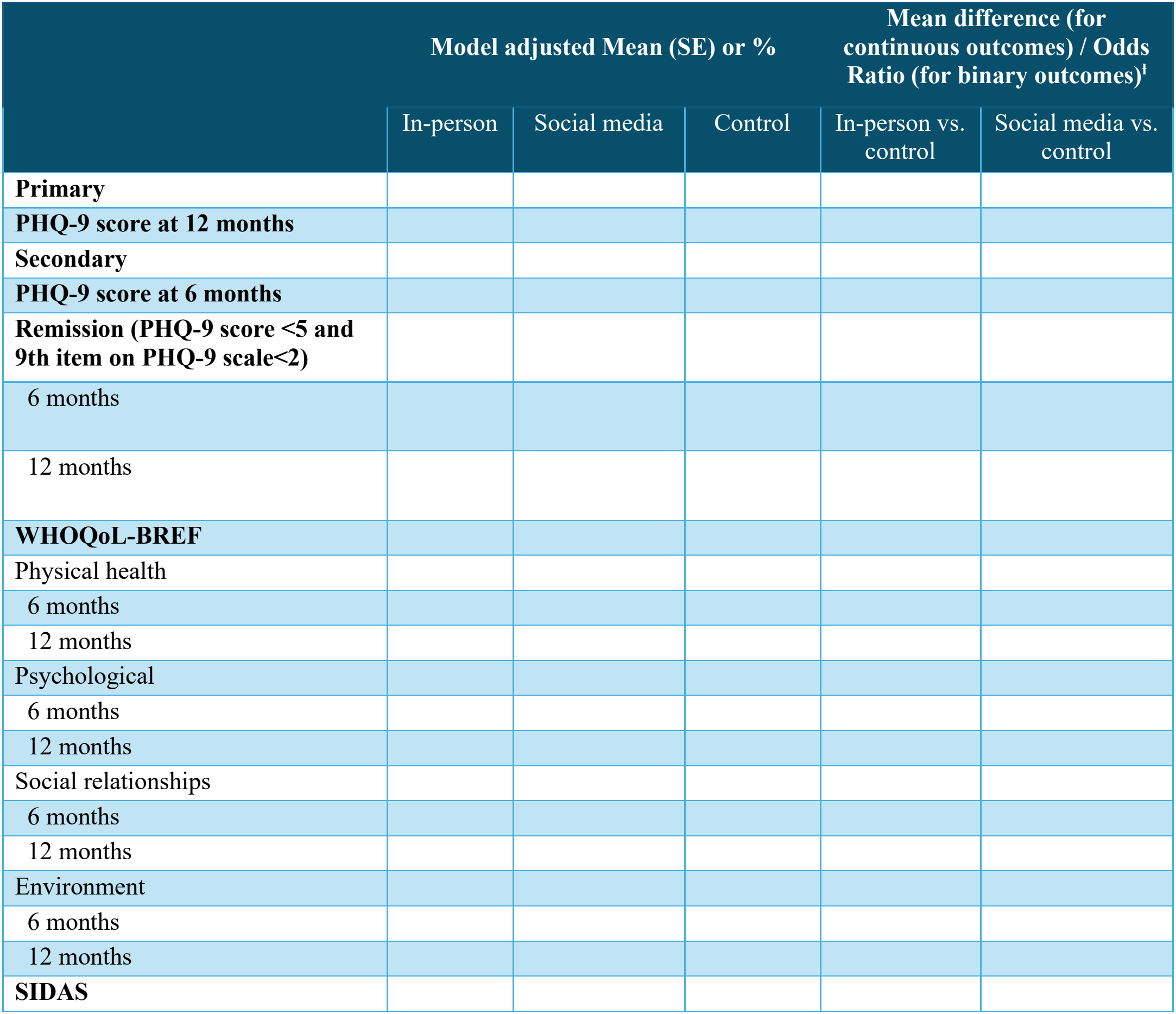
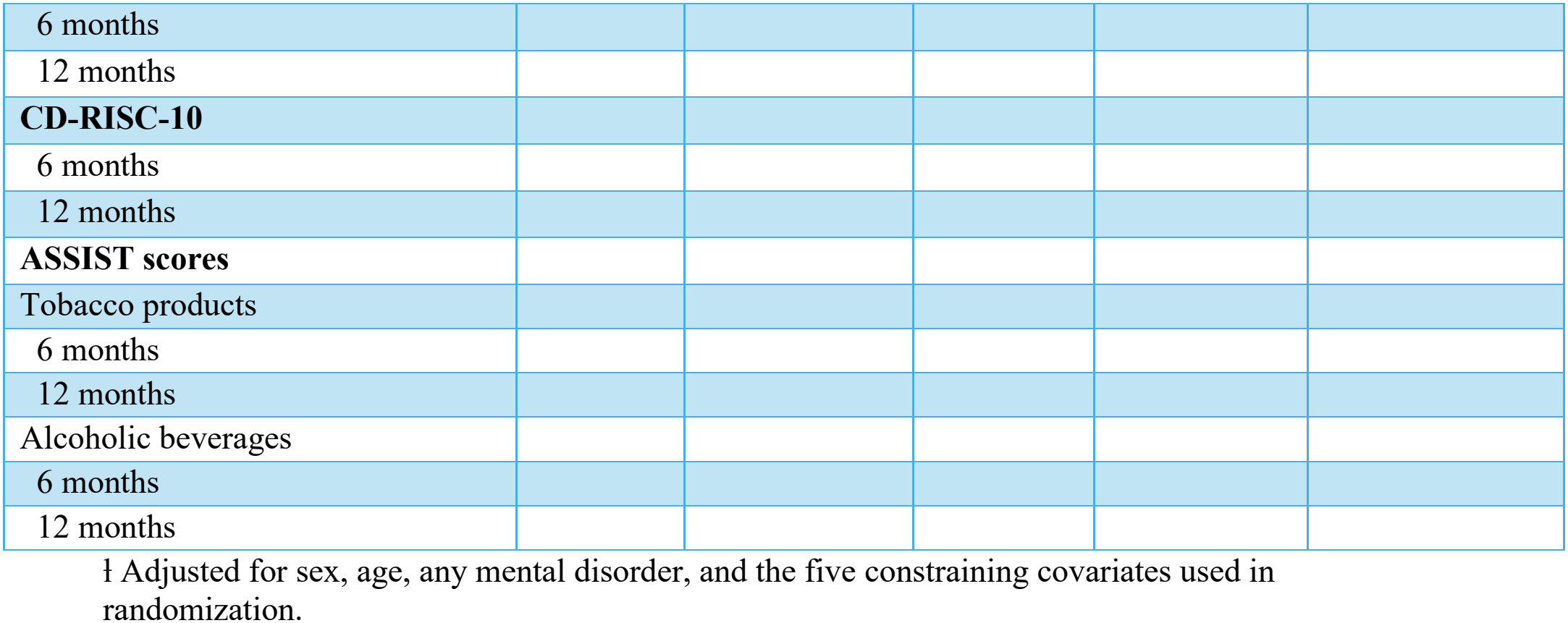
Outcome analysis-Adjusted for key covariates.

**Table 10.** Primary outcomes – controlled multiple imputation analysis.

|  | **Mean difference (95% Confidence Interval)** |  |  |  |
|  | **In-person vs. control** |  | **Social media vs. control** |  |
| **Outcome** | **Unadjusted** | **Adjusted<sup>¶</sup>** | **Unadjusted** | **Adjusted<sup>¶</sup>** |
|---|---|---|---|---|
| **PHQ-9 at 12 months** |  |  |  |  |

¶ Adjusted for sex, age, any mental disorder, and the five constraining covariates used in randomization.

**Table 11.**
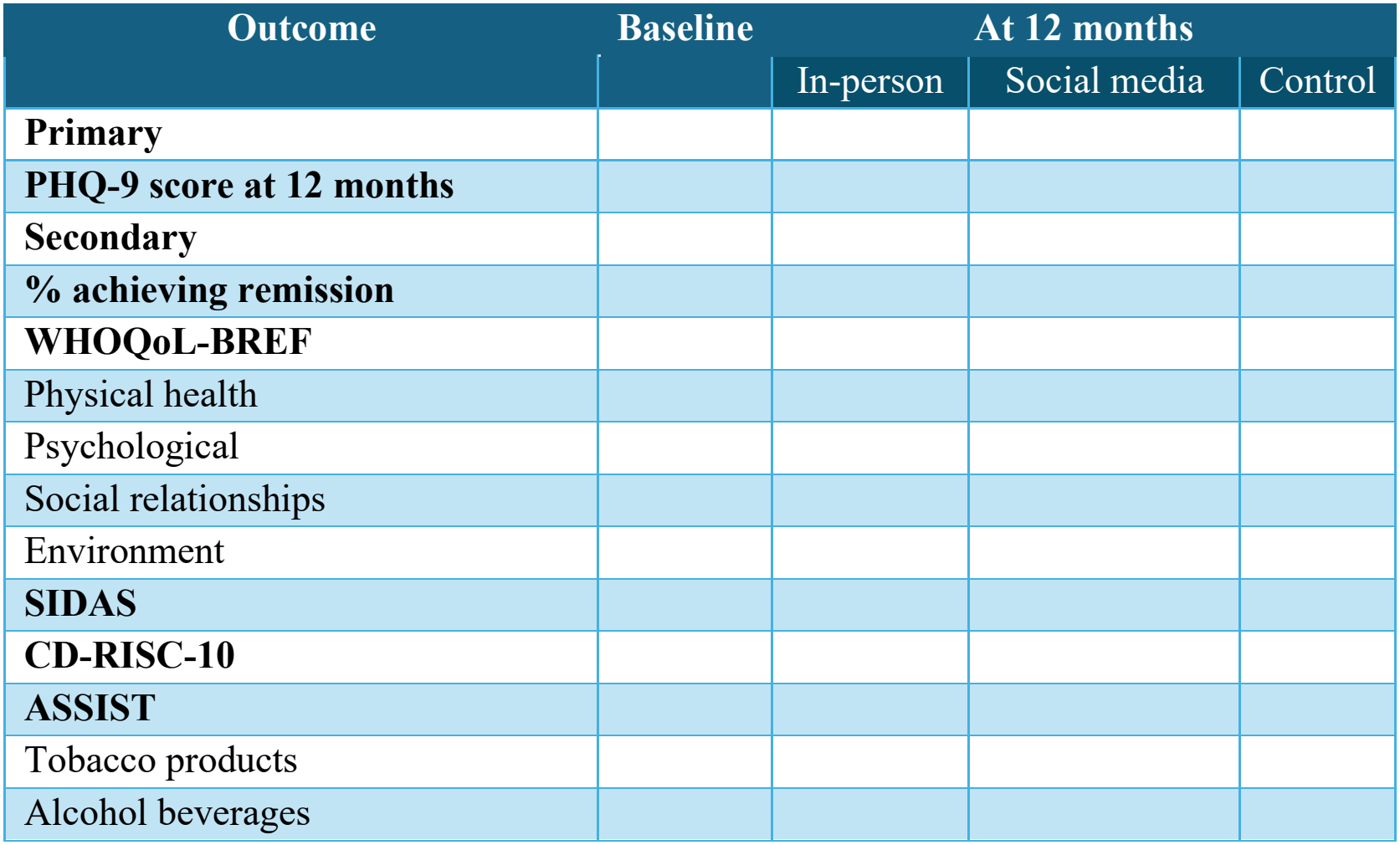
ICC for primary and secondary outcomes.

**Table 12.** Baseline characteristics for participants by availability of 12-month PHQ-9 score.

|  | 12-month PHQ-9 score available<br>N = XX | Missing 12-month PHQ-9 score<br>N = XX |
|---|---|---|
| Sex |  |  |
| Male |  |  |
| Female |  |  |
| Age |  |  |
| N |  |  |
| Mean (SD) |  |  |
| Median (Q1, Q3) |  |  |
| Min, Max |  |  |
| Marital status |  |  |
| Currently married |  |  |
| Never married |  |  |
| Separated |  |  |
| Divorced |  |  |
| Widows |  |  |
| Education |  |  |
| Dropout student |  |  |
| No schooling |  |  |
| Primary/Upper School (5th class to 7th class) |  |  |
| Secondary/Higher Secondary School |  |  |
| Under graduation and above (Under graduation, post-graduation, diploma/certificate course, nursing and ITI) |  |  |
| Occupation |  |  |
| Student |  |  |
| Unemployed |  |  |
| Organized sector (Government employee, private employee) |  |  |
| Unorganized sector (Agriculture labourer, domestic worker, manual labourer, skilled worker, vendor/trader) |  |  |
| Housewife |  |  |
| Religious leaders |  |  |
| Contractors |  |  |
| Living arrangement |  |  |
| Family |  |  |
| Relatives |  |  |
| Friends |  |  |
| Alone |  |  |
| Others |  |  |
| **History of mental disorder** |  |  |
| Ever diagnosed with a mental disorder |  |  |
| Yes |  |  |
| No |  |  |
| Treatment for mental disorder (among those who were diagnosed for mental disorder) |  |  |
| Yes |  |  |
| No |  |  |
| Family history of mental illness |  |  |
| Yes |  |  |
| No |  |  |
| **Social media usage** |  |  |
| Own smart phone |  |  |
| Yes |  |  |
| No |  |  |
| Access to smart phone (among those who didn't own a smart phone) |  |  |
| Yes |  |  |
| No |  |  |
| Use social media |  |  |
| Yes |  |  |
| No |  |  |
| Most used platform (among those who use social media) |  |  |
| Instagram |  |  |
| Facebook |  |  |
| YouTube |  |  |
| Others |  |  |
| Weekly activity on social media (among those who use social media) |  |  |
| On weekends and holidays only |  |  |
| All days |  |  |
| Time spent on social media (among those who use social media) |  |  |
| Up to 30min |  |  |
| Between half an hour to one hour |  |  |
| Between one hour to two hours |  |  |
| More than two hours |  |  |

**Table 13.** Direct comparisons between the two intervention arms (social media vs. in-person)-Unadjusted.

|  | **Model adjusted Mean (SE) or %** |  | **Mean difference (for continuous outcomes) / Odds Ratio (for binary outcomes)** |
|  | In-person | Social media | In-person vs. social media |
|---|---|---|---|
| **Primary** |  |  |  |
| **PHQ-9 score at 12 months** |  |  |  |
| **Secondary** |  |  |  |
| **PHQ-9 score at 6 months** |  |  |  |
| **Remission (PHQ-9 score <5 and 9th item on PHQ-9 scale<2)** |  |  |  |
| 6 months |  |  |  |
| 12 months |  |  |  |
| **WHOQoL-BREF** |  |  |  |
| Physical health |  |  |  |
| 6 months |  |  |  |
| 12 months |  |  |  |
| Psychological |  |  |  |
| 6 months |  |  |  |
| 12 months |  |  |  |
| Social relationships |  |  |  |
| 6 months |  |  |  |
| 12 months |  |  |  |
| Environment |  |  |  |
| 6 months |  |  |  |
| 12 months |  |  |  |
| **SIDAS** |  |  |  |
| 6 months |  |  |  |
| 12 months |  |  |  |
| **CD-RISC-10** |  |  |  |
| 6 months |  |  |  |
| 12 months |  |  |  |
| **ASSIST scores** |  |  |  |
| Tobacco products |  |  |  |
| 6 months |  |  |  |
| 12 months |  |  |  |
| Alcoholic beverages |  |  |  |
| 6 months |  |  |  |
| 12 months |  |  |  |

